# T-MOSS: Temporal responses to recurrent perturbations provide new dimensions of sleep

**DOI:** 10.64898/2026.12.14.26370163

**Authors:** Jiahao Fan, M. Brandon Westover, Janet M. Mullington, Yue Leng, Guo-Qiang Zhang, Xiaojin Li, Qian Xiao, Katie L Stone, Susan Redline, Robert J. Thomas, Licong Cui, Haoqi Sun

## Abstract

Sleep involves coordinated activity across brain and body, yet inter-individual variation in sleep is incompletely captured by conventional summaries. Here, we introduce Temporal responses of Multi-Organ Sleep to Stressor (T-MOSS), a framework that treats recurrent respiratory events as repeated physiological perturbations and quantifies the resulting multi-organ temporal responses. Applied to respiratory events (apnea and hypopnea), T-MOSS yielded 42 response axes from cortical and autonomic signals, oxygenation, and sleep stages. The axes were reproduced in 4 community-based cohorts (SHHS, MESA, MrOS, SOF, n = 10,897) (median similarity of axes, 0.983) and were weakly correlated with conventional metrics. 21 axes were associated with all-cause mortality, and 5 were replicated in an independent clinical cohort at MGH (n = 7,319), after adjustment for demographics and sleep metrics. In a phenome-wide association study, the response axes were associated with 151 prevalent and 109 incident disease phenotypes spanning mental, circulatory, metabolic, and neurological categories. These findings establish new, reproducible, and interpretable dimensions of sleep physiology that complement frequency- and burden-based metrics and connect event-locked multi-organ responses to health outcomes.

## Introduction

Good sleep is critical to health, and impaired sleep has widespread adverse impacts on multiple organ systems and their interactions. Why individuals with similar burdens of sleep disturbance, regardless of cause, have different health outcomes remains a fundamental question in sleep medicine. Defining sleep quality that relates to health outcomes remains ambiguous^1^. Since sleep reflects coordinated physiology across multiple organ systems, we need multi-organ and interpretable descriptions of sleep quality. However, conventional objective metrics compress this multidimensional physiology into sleep macrostructure and event frequency and burden in one or two organ systems^2^, providing an incomplete view of physiological variation. Indeed, randomized trials of continuous positive airway pressure (CPAP) in patients with obstructive sleep apnea (OSA) have not shown a reduction in cardiovascular disease risk^3–5^, possibly reflecting suboptimal adherence and heterogeneity among patients with similar OSA severity. Characterizing how the body responds to sleep disturbance, rather than how often it occurs, may help explain this heterogeneity. For example, individuals with similar apnea-hypopnea index (AHI) can exhibit markedly different subjective features, such as insomnia and sleepiness; biological responses across the brain^6^, heart^7^, circulation^8^, metabolic^9^, and motor systems^10^; and mortality risks^11,12^. Recent advances in multimodal sleep foundation models provide a more data-driven picture of sleep and the associated health outcomes^13^. However, the interpretation remains difficult and cannot be attributed to specific physiology^14^.

We propose a new dimension of sleep physiology: how multi-organ physiology responds to stressors, in addition to their frequencies and burdens. We term it the Temporal responses of Multi-Organ Sleep to Stressor (T-MOSS) framework. Repeated stressors create longitudinal changes within a night, offering a natural experiment to study average multi-organ response dynamics^7,12^ anchored to stressor events with high signal-to-noise ratio. T-MOSS normalizes the responses against each individual’s stage-matched background activity and decomposes the responses into low-dimensional axes. Each axis describes a temporal pattern, such as differences in response magnitude, timing, or recovery.

We applied the T-MOSS framework to respiratory events (apnea and hypopnea) detected using human-performance AI models to ensure accuracy and consistency, using four community-based cohorts (N = 10,897) and an independent clinical cohort from Massachusetts General Hospital (MGH; N = 7,319) (Fig. 1). The 42 response axes were reproducible across cohorts and correlated only modestly with conventional sleep metrics, suggesting that they capture aspects of sleep physiology not reflected in these metrics. 21 axes were associated with all-cause mortality after adjustment for demographics and conventional sleep metrics, including AHI, nocturnal hypoxemia, and arousal index. When validated on MGH, 18 retained the same direction of association and 5 remained significant after correction for multiple testing. Phenome-wide analyses in MGH further linked the response axes to prevalent and incident diseases across circulatory, endocrine-metabolic, respiratory, neurological, and mental disorder categories.

**Fig. 1.**
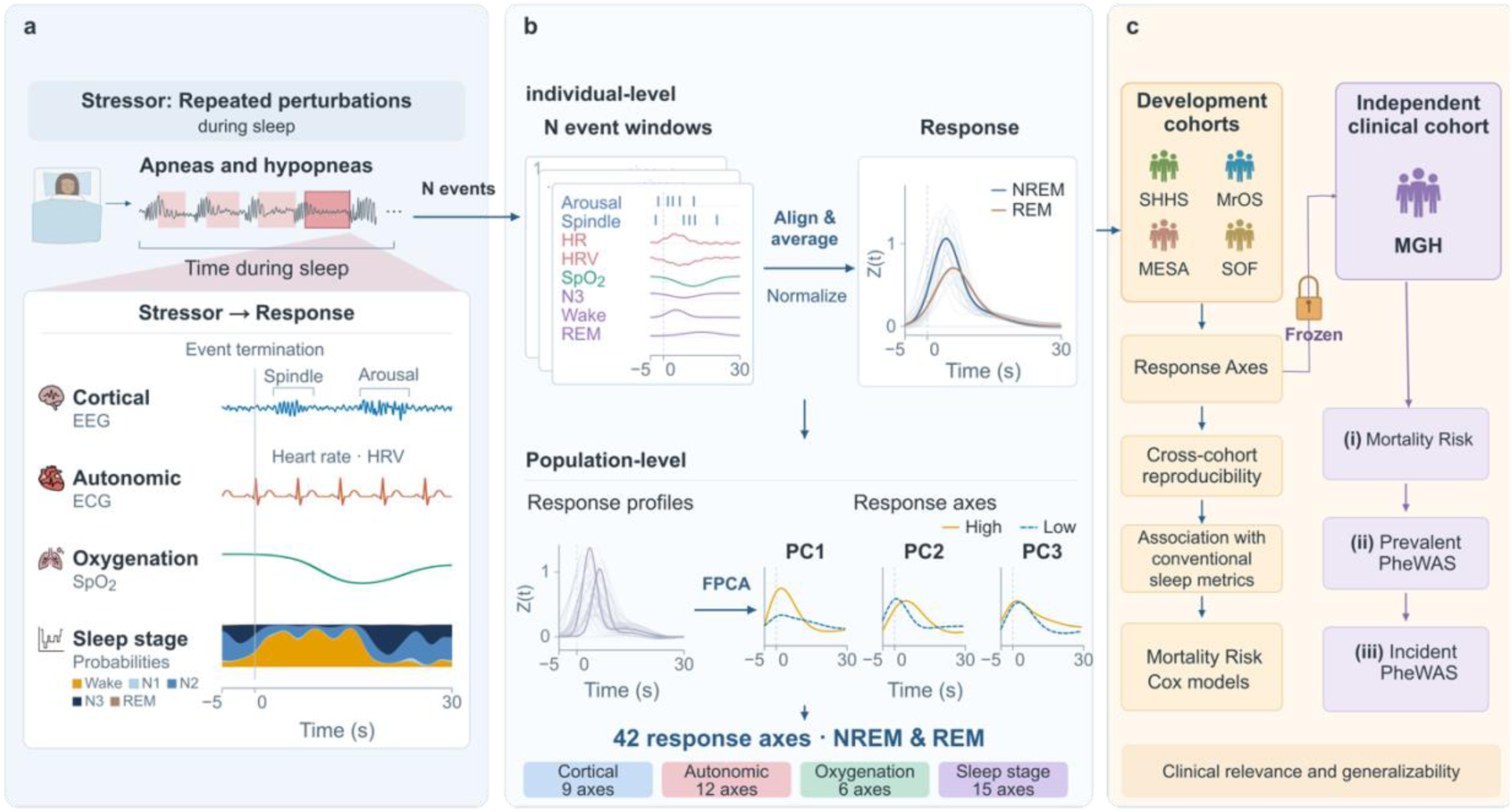
Overview of the T-MOSS framework and study design. **a**, Apneas and hypopneas were treated as recurrent physiological perturbations. Event termination (t = 0) anchored responses across four domains: cortical, autonomic, oxygenation and sleep stage. **b,** For each participant, physiological responses to respiratory events were calculated separately during NREM and REM sleep by averaging signals from −5 to +30 s. The averaged curves were standardized using background references from random windows in the same participant and sleep stage, yielding response profiles, Z(t). Eight responses were analyzed during NREM and six during REM sleep. Functional principal component analysis (FPCA) identified three major patterns of variation for each response (PC1–PC3), yielding 42 response axes. PC scores quantified each participant’s position along these axes. Solid and dashed curves show the mean response displaced by +1 and −1 SD along each axis, respectively. **c,** Pooled response axes were derived across four community-based cohorts (SHHS, MrOS, MESA and SOF), with equal weight assigned to each cohort. Analyses assessed cross-cohort reproducibility, correlations with conventional sleep metrics and associations with all-cause mortality. The axes, orientations and score transformations were kept fixed when applied to the independent MGH clinical cohort. MGH analyses evaluated prespecified mortality associations, prevalent disease associations through PheWAS and incident disease associations using Cox models. NREM: non-rapid eye movement; REM: rapid eye movement; PheWAS: phenome-wide association study.

## Results

### 1. Overview of study cohorts

The community-based cohorts (hereafter termed development cohorts) comprised 10,897 participants: SHHS (n = 5,615; aged 63.1 ± 11.2 years), MrOS (n = 2,852; aged 76.4 ± 5.5 years), MESA (n = 1,989; aged 68.5 ± 9.1 years) and SOF (n = 441; aged 82.8 ± 3.1 years) (Extended Data Table 1). Men accounted for 47.6% of participants in SHHS and 46.0% in MESA, whereas MrOS included only men and SOF only women. Among the 10,418 participants with mortality follow-up, 3,689 (35.4%) died; mean follow-up ranged from 6.4 to 12.0 years across cohorts. The independent clinical cohort MGH comprised 7,319 patients (aged 49.7 ± 15.5 years; 48.5% men) under the same exclusion criterion. Among the 6,993 patients with mortality follow-up, 326 (4.7%) died during a mean follow-up of 10.9 ± 3.6 years.

### 2. Responses to respiratory-event termination show a coordinated multi-organ temporal structure

Across four community-based cohorts, the 14 population-averaged responses (8 in NREM: arousal and spindle probability, heart rate, RMSSD, SpO2, and wake, N3 and REM probability; the same responses except spindle and N3 probability in REM; Fig. 1 and Methods) showed distinct event-locking temporal patterns against the null distribution (Fig. 2a). Together, these responses may serve as proxies for the cortical, autonomic, oxygenation and sleep-stage processes engaged at respiratory-event termination (Methods). Arousal probability, wake probability and heart rate rose around event termination, whereas SpO2 declined only after termination, and several responses were biphasic: heart rate fell below and then rose above the null, and spindle probability rose and then fell below it. To examine how responses co-varied within individuals, we computed the signed functional cosine similarity between responses separately for NREM and REM and summarized each pair by its median across participants within each cohort (Fig. 2d; Methods). As expected, the matrices separated responses that rose above the null after termination from those that fell below it, but coupling strength varied markedly between pairs. Arousal was most tightly coupled with wake probability (cohort medians 0.70–0.77 in NREM), whereas heart rate and RMSSD, although both rose after termination, showed near-zero similarity (−0.06 to 0.19), indicating that the two autonomic measures carried non-redundant information. Heart rate was inversely coupled with SpO2 in REM (−0.51 to −0.48) but only weakly in NREM (−0.23 to −0.14). These relationships were highly consistent across cohorts, with Pearson correlations between cohort-specific similarity matrices of 0.869–0.988 for NREM and 0.962–0.997 for REM (Fig. 2c).

**Fig. 2.**
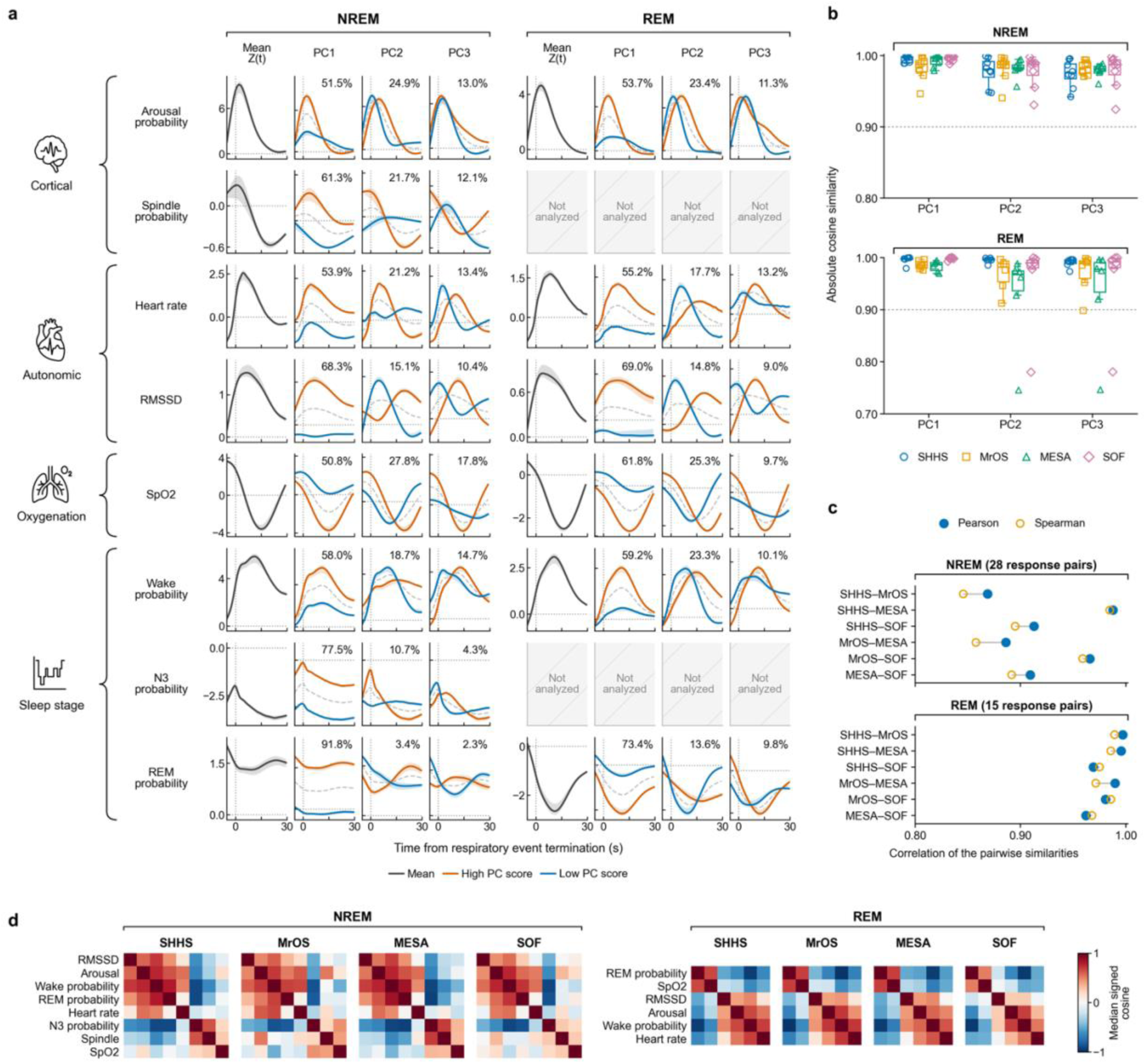
Multisystem response profiles and their low-dimensional structure across four community cohorts. **a,** Eight responses were derived in NREM (arousal and spindle probability, heart rate, RMSSD, SpO2, and wake, N3 and REM probability) and six in REM (excluding spindle and N3 probability), yielding 14 responses. Mean response profiles and variation along PC1–PC3 for eight responses to events ending in NREM sleep (left) and six in REM sleep (right). Z(t) expresses the standardized deviation from each participant’s background activity in the same sleep stage, from −5 to +30 s relative to respiratory-event termination. Grey curves show the mean pooled across SHHS, MrOS, MESA and SOF. Orange and blue curves show this mean displaced by +1 and −1 s.d. along each PC, respectively. Percentages indicate variance explained; shading shows the pointwise range across four leave-one-cohort-out (LOCO) refits. Each small plot uses its own vertical scale. Spindle and N3 probability were analyzed in NREM sleep only. **b,** Cross-cohort reproducibility of response axes. Each point compares one axis derived from three cohorts with its matched axis derived independently in the held-out cohort, using absolute functional cosine similarity. There are 96 NREM and 72 REM points; colors and symbols identify the held-out cohort. Boxes show the median and interquartile range (IQR); whiskers extend to the most extreme values within 1.5 × IQR. The dashed line marks 0.90. **c,** Cross-cohort agreement of the response similarity matrices in d, assessed separately for NREM (top; 28 response pairs) and REM (bottom; 15 response pairs). Each row compares two cohorts using the unique off-diagonal matrix entries. Filled blue and open orange circles show Pearson and Spearman correlations, respectively. **d,** signed functional cosine similarity between the 14 response profiles, calculated within participants and summarized as the median within each cohort. Red and blue indicate positive and negative similarity, respectively. Rows and columns follow the same order across cohorts. NREM: non-rapid eye movement; REM: rapid eye movement; PC: principal component; RMSSD: root mean square of successive differences between interbeat intervals; SpO₂: peripheral oxygen saturation.

### 3. Low-dimensional response axes capture inter-individual variation and are reproducible across cohorts

We applied functional principal component analysis (FPCA) to decompose each response into functional principal components (PCs, also termed response axes hereafter). Each PC represents a temporal pattern of variation around the mean response. We first assessed the reproducibility of these axes across the four development cohorts using a leave-one-cohort-out (LOCO) evaluation protocol (Fig. 2b; ‘Cross-cohort reproducibility of the response axes’ in Methods). In each LOCO fold, a PC basis was estimated from three cohorts and compared with a basis estimated independently in the held-out cohort. Across the 56 held-out bases (that is, 4 cohorts × 14 responses), the first three PCs jointly explained a median of 93.14% of the variance (interquartile range [IQR], 89.90%–96.56%), indicating that inter-individual variation in each response was concentrated in a small number of temporal patterns. We then quantified the similarity between matched PCs of the three-cohort basis and the held-out-cohort basis. Across 168 matched comparisons (that is, 4 cohorts × 14 responses × 3 PCs), the median cosine similarity was 0.983 (IQR, 0.968–0.992) averaged across bootstrap replicates, with the cosine similarity ≥0.90 in 163 comparisons (97.0%). Thus, three response axes captured most inter-individual variation and were reproducible across cohorts.

To interpret the response axes, we visualized the perturbation curves of PCs (‘Derivation of low-dimensional response axes using functional principal component analysis’ in Methods; Fig. 2a). These curves illustrated how the responses change as an individual moves along each axis. PC1 generally captured variation in the overall magnitude, whereas subsequent PCs represented more specific temporal deformations, including differences in timing, delay, decay, oscillation, and reactivity. For example, the three PCs for NREM arousal reflected magnitude (PC1), timing (PC2), and later post-event decay (PC3). Similar component-specific temporal patterns were observed across cortical, autonomic, oxygenation, and sleep stage likelihood responses during both NREM and REM. For readability, we present each PC’s observed patterns in Extended Data Fig. 1.

Measurement reliability of the response-axis scores was estimated using repeated random split-half analyses of respiratory events within each participant (Extended Data Fig. 6). To assess sensitivity to the annotation source, response axes and scores derived from manual annotations were compared with those derived from AI-based annotations in the development cohorts (Extended Data Fig. 7).

### 4. Response axes are modestly correlated with conventional sleep metrics

To characterize the association between the PCs and conventional sleep measures, we pooled within-cohort Spearman correlations across the four community-based cohorts using random-effects meta-analysis (Fig. 3; ‘Associations with conventional sleep characteristics’ in Methods). Across the 42 response axes, correlations were weak for demographics (median |ρ| = 0.059 for age and 0.045 for BMI); modest for AHI (0.107), T90 (0.079), hypoxic burden (0.099) and arousal index (0.078); and also weak for total sleep time (0.050), sleep efficiency (0.053), NREM% (0.069) and REM% (0.068). The strongest correlations were observed in measures of AHI, hypoxic burden and arousal. For example, NREM N3-probability PC2 was correlated with AHI (ρ = 0.456 [95% CI, 0.422–0.488]; q < 0.001), NREM SpO₂ PC2 score with hypoxic burden (ρ = 0.380 [0.300–0.455]; q < 0.001), and NREM arousal PC1 score with the arousal index (ρ = 0.324 [0.307– 0.341]; q < 0.001). These associations showed concordant directions across all four cohorts, although their magnitudes varied between cohorts. We next examined whether the response axis scores captured health outcome-relevant information beyond conventional sleep metrics.

**Fig. 3.**
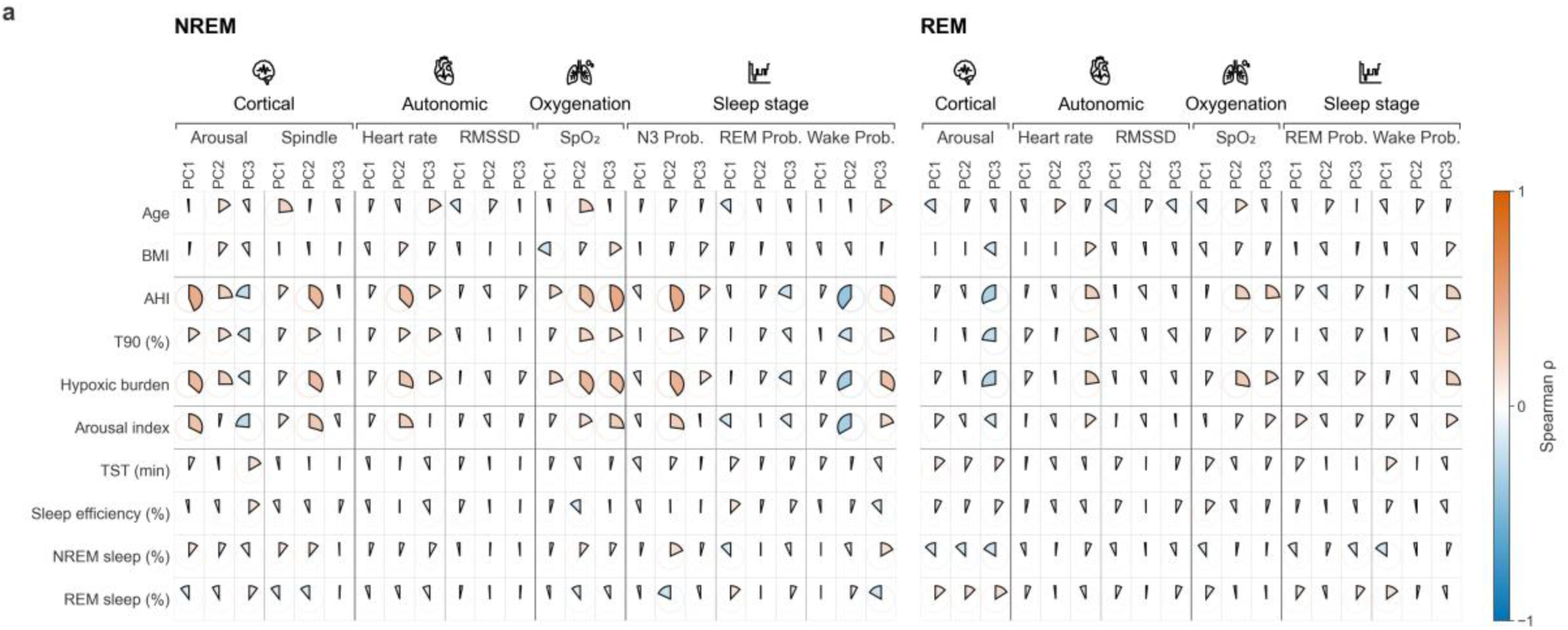
Response principal components show modest correlations with demographic and conventional sleep metrics. **a**, Meta-analyzed Spearman correlations between 42 PC axes and demographic and conventional sleep metrics across four community-based cohorts: SHHS, MrOS, MESA, and SOF. Cohort-specific Spearman correlations were Fisher-z transformed, pooled using random-effects meta-analysis with the DerSimonian-Laird estimator and back-transformed to Spearman correlation (ρ). Across the 420 associations, the median |ρ| = 0.070, with an interquartile range of 0.035 to 0.119, and a range of −0.394 to 0.456. Each circle starts at 12 o’clock; positive correlations fill clockwise and negative correlations counterclockwise, with sector angle proportional to |ρ|. Orange and blue denote positive and negative correlations, respectively. AHI: apnea-hypopnea index; BMI: body mass index; RMSSD: root mean square of successive differences between normal-to-normal intervals; T90: percentage of sleep with SpO_2_ below 90%; TST: total sleep time.

### 5. Response axes are associated with all-cause mortality independent of conventional sleep metrics

To evaluate the prospective clinical relevance of the response axes, we examined their associations with all-cause mortality across the four community-based cohorts using cohort-specific Cox PH models followed by random-effects meta-analysis (that is, adjusted for age, sex, race, BMI, AHI, total sleep time, T90, arousal index and NREM or REM sleep percentage; Fig. 4a and Extended Data Fig. 3; ‘Survival analysis of mortality risk in community cohorts’ in Methods). Among the 42 axes, 21/42 (50.0%) were associated with all-cause mortality after the Benjamini-Hochberg false discovery rate (BH-FDR) correction, including 13 NREM and 8 REM axes spanning cortical, autonomic, oxygenation and sleep stage probabilities. For example, higher REM arousal PC1 score was associated with lower mortality risk (pooled HR = 0.876 [95% CI, 0.841–0.913]; q < 0.001; I² = 0%). NREM spindle PC2 score (pooled HR = 0.907 [0.875–0.941]; q < 0.001; I² = 20.5%) and NREM RMSSD PC1 (pooled HR = 0.904 [0.874–0.935]; q < 0.001; I² = 0%) were also associated with lower mortality risk. In contrast, higher NREM N3-probability PC1 (pooled HR = 1.095 [1.047–1.145]; q < 0.001; I² = 8.99%) and heart rate NREM PC3 (pooled HR = 1.078 [1.043–1.114]; q < 0.001; I² = 0%) were associated with increased mortality risk. The mortality-associated axes were generally consistent across cohorts, with median I² = 0% (IQR, 0–17.4%; range, 0–56.1%) among the 21 significant axes.

**Fig. 4.**
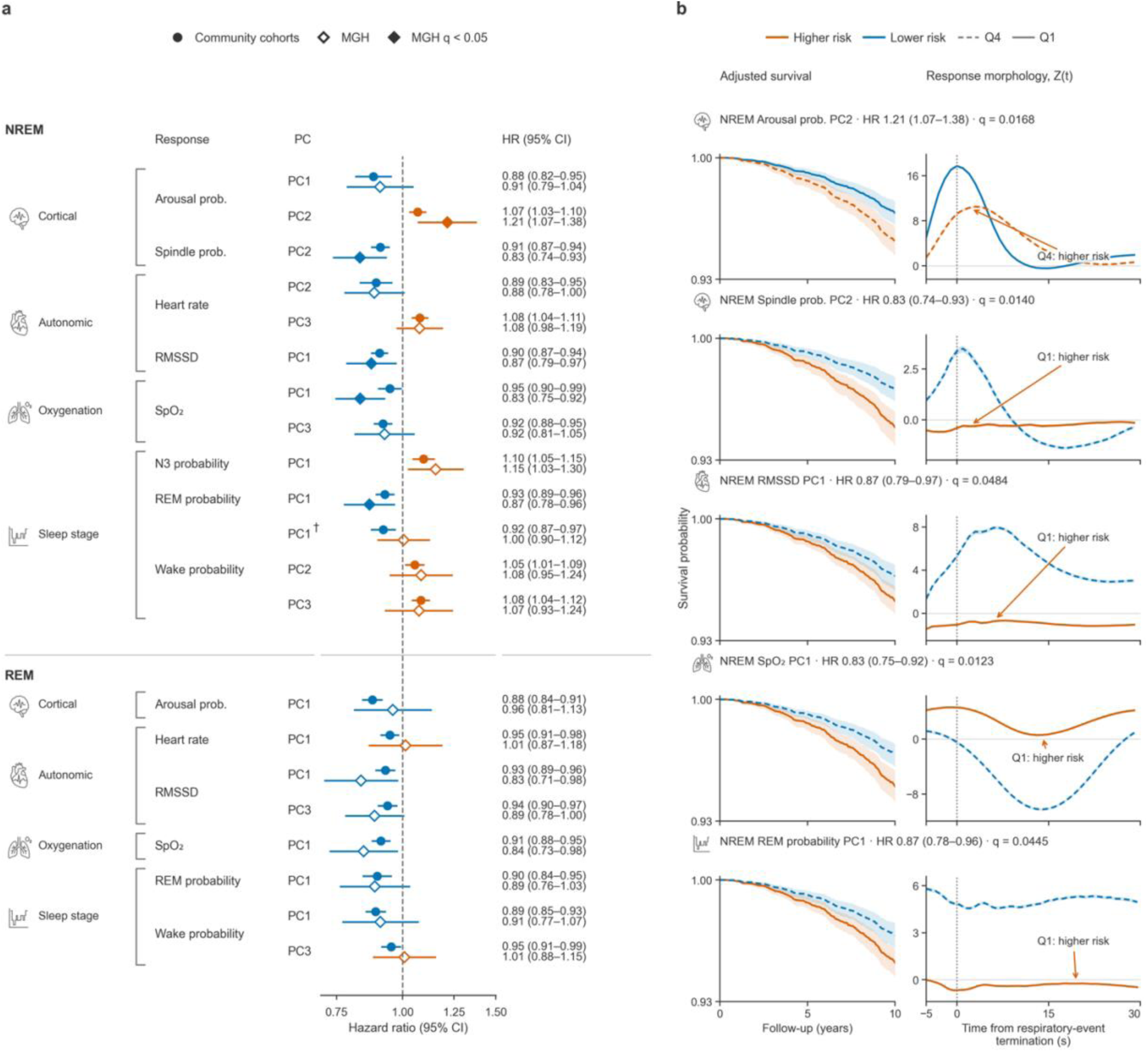
Mortality-associated response axes identified in community cohorts replicate in an independent clinical cohort. **a**, Associations with all-cause mortality for the 21 response axes that reached Benjamini–Hochberg false-discovery-rate (BH-FDR) q < 0.05 among the 42 axes tested in the community cohorts. Circles denote pooled estimates from random-effects meta-analysis of cohort-specific Cox proportional hazards models in SHHS, MrOS, MESA and SOF. Diamonds denote estimates in MGH, where participants were projected onto the frozen community-derived basis. Filled diamonds indicate the 5 axes that reached BH-FDR q < 0.05 within the prespecified family of 21 axes in MGH. All 5 had the same effect direction as in the community cohorts, and 18 of the 21 axes were direction-concordant overall. Points and horizontal lines show hazard ratios (HRs) and 95% confidence intervals (CIs) per 1-s.d. higher PC score, with the s.d. estimated in the pooled community cohorts. All models were adjusted for age, sex, race, BMI, AHI, total sleep time, T90, arousal index and the sleep-stage percentage corresponding to each axis. Blue denotes HR < 1 and vermilion denotes HR > 1. †, significant departure from linearity in restricted cubic spline analysis (BH-FDR q < 0.05). **b,** Covariate-adjusted survival curves in MGH (left) and mean response profiles (right) for the five replicated axes, all of which were NREM axes. Each panel header gives the MGH HR (95% CI) and q value. Adjusted survival was averaged over observed covariates, with the PC score fixed at the median of the lowest (Q1) or highest (Q4) quartile. Response profiles show mean Z(t) around respiratory-event termination for participants in Q1 and Q4. Z(t) is the event-locked response standardized against a participant-specific null distribution estimated from event-independent windows in the same sleep background. Solid lines denote Q1 and dashed lines denote Q4. Vermilion denotes the higher-risk quartile and blue denotes the lower-risk quartile. Shading indicates pointwise 95% CIs, estimated from 500 participant-level bootstrap refits for survival curves and 1,000 bootstrap resamples for response profiles. AHI: apnea–hypopnea index; BMI: body mass index; MGH: Massachusetts General Hospital; PC: principal component; T90: percentage of total sleep time with SpO₂ below 90%.

To examine potential nonlinear associations, we fitted three-knot restricted cubic spline models for all 42 response axes (Methods). After BH-FDR correction, two NREM axes showed evidence of nonlinearity. NREM wake-probability PC1, which was associated with lower mortality risk in the linear analysis (pooled HR = 0.919; q < 0.001), showed higher hazard at low scores and a plateau at high scores (q for nonlinearity = 0.039). NREM RMSSD PC2 showed no linear association (pooled HR = 1.023; q = 0.194) but showed an overall spline association (q <0.001) with an inverted U-shaped curve (q for nonlinearity = 0.039) (Extended Data Fig. 4).

To examine whether the mortality associations differed by sex, we tested PC scores × sex interactions in SHHS and MESA (the two cohorts that included both sexes). No interaction survived BH-FDR correction (all q ≥ 0.97). Matched NREM and REM axes had nearly identical temporal shapes (median functional cosine similarity, 0.952; IQR, 0.903–0.981; 16 pairs), but individual scores were only modestly correlated between stages (median r = 0.299; IQR, 0.235– 0.351). To examine whether the mortality associations differed between NREM and REM, we used joint Cox PH models including both NREM and REM axes for matched responses. Three of 16 matched axes showed different NREM vs. REM mortality associations (q < 0.001, Wald test of coefficients): wake probability PC3 (pooled HR=1.09 [95% CI, 1.05–1.14] in NREM vs 0.94 [0.90–0.98] in REM), heart rate PC3 (1.07 [1.03–1.11] vs 0.92 [0.86–0.99]) and REM probability PC1 (0.95 [0.91–0.99] vs 1.11 [1.05–1.18]). The remaining 13 contrasts did not survive correction.

Results for all PC–mortality associations and exploratory analyses of cardiovascular mortality are presented in Extended Data Fig. 3. Sensitivity analysis using manual annotations of respiratory events and arousals showed that most response axes retained the same direction of association with all-cause mortality (Extended Data Fig. 8).

### 6. Five mortality-associated response axes replicate in an independent clinical cohort

To test whether the mortality-associated response axes identified in the community-based cohorts were transferable to an independent clinical population, we evaluated their associations with all-cause mortality in MGH (N = 6,993; 326 deaths). Scores for the 21 mortality-associated axes were obtained by projection onto the frozen development-cohorts-derived axes (‘External validation of mortality associations in MGH’ in Methods; Fig. 4a). Of the 21 prespecified axes, 18 retained the same effect direction in MGH, 8 reached nominal P < 0.05 and 5 survived BH-FDR correction. All five validated axes were NREM axes and spanned multiple physiological domains. Higher arousal PC2 was associated with increased mortality risk (HR = 1.214 [95% CI, 1.071–1.376]; q = 0.017), whereas higher SpO₂ PC1 (HR = 0.831 [0.748–0.924]; q = 0.012), spindle PC2 (HR = 0.830 [0.741–0.930]; q = 0.014), REM-probability PC1 (HR = 0.865 [0.777–0.964]; q = 0.045) and RMSSD PC1 (HR = 0.873 [0.785–0.970]; q = 0.048) were associated with lower mortality risk. Fig. 4b compares the response profiles of the five axes between high- and low-risk groups.

### 7. Response axes are associated with prevalent diseases across multiple phenotype categories

We next performed a PheWAS in MGH (Fig. 5a,b; ‘Phenome-wide association study (PheWAS)’ in Methods). In total, 34,065 response axis–phecode pairs spanning 886 phecodes were tested, adjusting for demographic and conventional sleep measures (that is, age, sex, race, BMI, AHI, total sleep time, T90, arousal index and NREM or REM sleep percentage). Of these, 367 associations (1.08%) survived global BH-FDR correction (q < 0.05), involving 151 distinct phecodes. Among the 311 associations involving phecodes assigned to established disease categories, 208 were from NREM axes and 103 from REM axes. Mental disorders accounted for the largest number of associations (n = 71), followed by circulatory (n = 51), neurological (n = 37), symptom (n = 36), endocrine or metabolic (n = 31) and respiratory (n = 22) categories. Across all 367 significant associations, cortical axes contributed 177, followed by sleep-stage probability (n = 99), autonomic (n = 61) and oxygenation (n = 30) axes; arousal axes alone accounted for 138. Associations spanned multiple disease categories and physiological domains, with 64 of the 151 phecodes (42.4%) associated with response axes from more than one physiological domain.

**Fig. 5.**
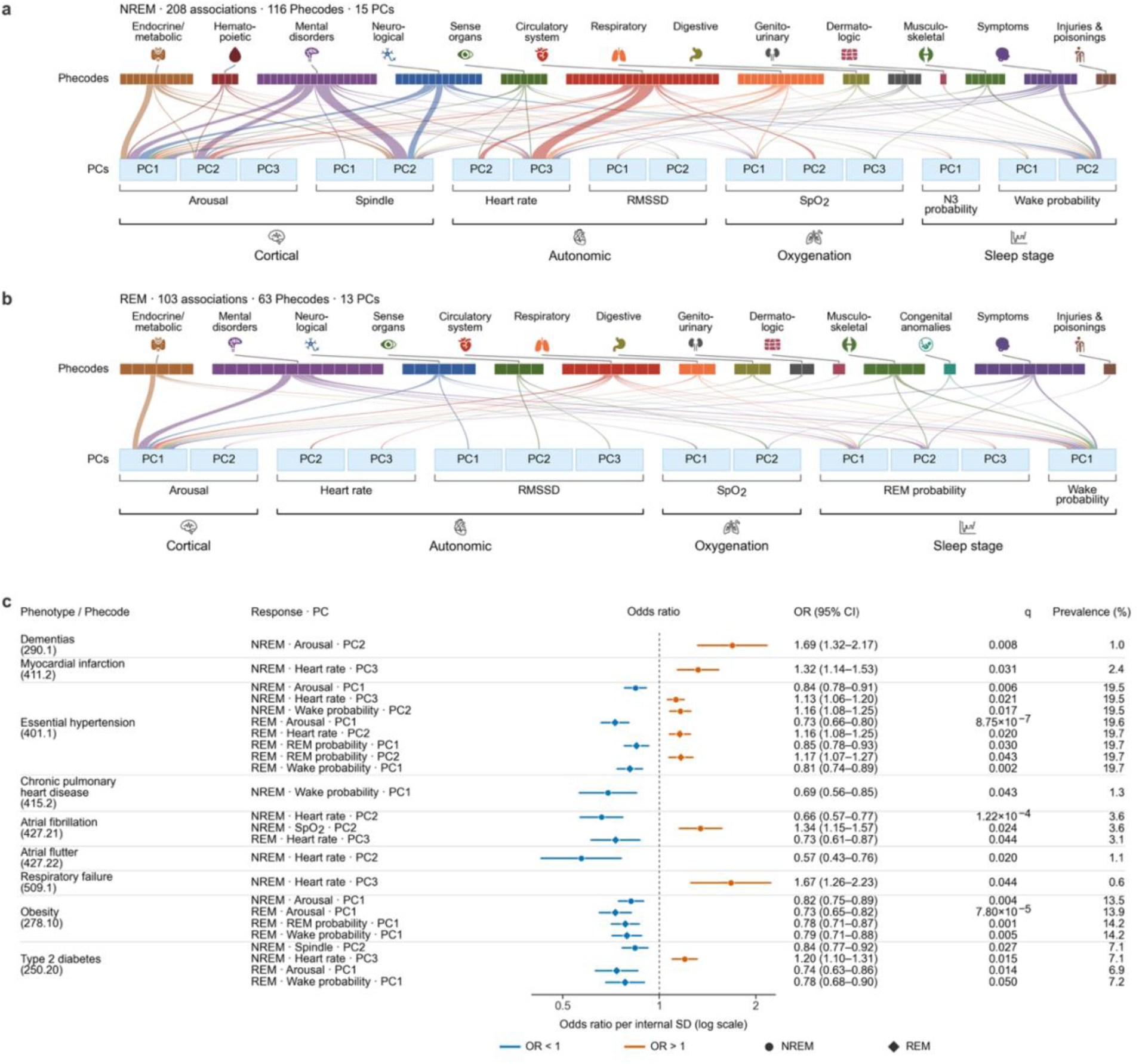
Phenome-wide associations of response axes with prevalent disease in MGH. Significant associations for NREM (a; 208 associations, 116 Phecodes, 15 response axes) and REM (b; 103 associations, 63 Phecodes, 13 response axes) responses. Across 34,065 tests, 367 associations involving 151 Phecodes reached global BH-FDR q < 0.05. Panels a and b show the 311 associations involving Phecodes with assigned disease categories; 56 associations involving uncategorized Phecodes are not shown in this figure. Response axes are grouped by physiological domain and Phecodes by disease category. Ribbon color indicates disease category, and ribbon width represents the number of significant associations between each axis and that category. **c,** Selected associations with prevalent cardiometabolic, respiratory and neurological diseases. Points and horizontal lines show odds ratios (ORs) and 95% confidence intervals per 1-s.d. higher PC score on a logarithmic scale. The s.d. was fixed at its value in the pooled community cohorts. Circles denote NREM axes and diamonds denote REM axes; blue indicates OR < 1 and vermilion indicates OR > 1. Models were adjusted for demographic and conventional sleep covariates (Methods). All q values reflect global BH-FDR correction across the 34,065 tests. The rightmost column shows disease prevalence in the corresponding axis-specific analysis sample. NREM: non-rapid eye movement; REM: rapid eye movement; PC: principal component; MGH: Massachusetts General Hospital.

Selected diseases illustrated this multidimensional organization (Fig. 5c). Cardiovascular diseases were associated with autonomic and oxygenation axes. Myocardial infarction was associated with NREM heart-rate PC3 (odds ratio [OR] per 1-SD higher score = 1.32 [95% CI, 1.14–1.53]; q = 0.031), whereas atrial fibrillation was associated with NREM heart-rate PC2 (OR = 0.66 [0.57–0.77]; q < 0.001) and NREM SpO₂ PC2 (OR = 1.34 [1.15–1.57]; q = 0.024). Essential hypertension showed associations with cortical, autonomic and sleep-stage axes during both NREM and REM, including NREM heart-rate PC3 (OR = 1.13 [1.06–1.20]; q = 0.021), REM arousal PC1 (OR = 0.73 [0.66–0.80]; q < 0.001) and REM wake-probability PC1 (OR = 0.81 [0.74– 0.89]; q = 0.002). Metabolic diseases also showed cross-domain associations. Type 2 diabetes was associated with NREM spindle PC2 (OR = 0.84 [0.77–0.92]; q = 0.027), NREM heart-rate PC3 (OR = 1.20 [1.10–1.31]; q = 0.015), REM arousal PC1 (OR = 0.74 [0.63–0.86]; q = 0.014) and REM wake-probability PC1 (OR = 0.78 [0.68–0.90]; q = 0.0496). Obesity similarly showed associations with cortical axes during both NREM and REM and with sleep-stage axes during REM.

### 8. Response axes are prospectively associated with incident disease

We next evaluated prospective associations between the 42 response axes and incident phecodes in MGH using Cox models adjusted for the same covariates as the PheWAS (Fig. 6a,b; ‘Phenome-wide association study (PheWAS)’ in Methods). Of 28,674 eligible axis–phecode tests across 683 phecodes (analytic N per model, 3,322–5,934), 188 associations involving 109 distinct phecodes survived BH-FDR correction (q < 0.05). Among the 164 associations involving phecodes assigned to established disease categories, 115 were from NREM axes and 49 from REM axes. Mental disorders accounted for the most associations (n = 34), followed by circulatory (n = 29), endocrine or metabolic (n = 20) and respiratory diseases (n = 16). Cortical, autonomic, sleep-stage probability and oxygenation axes contributed 74, 66, 31 and 17 associations, respectively.

**Fig. 6.**
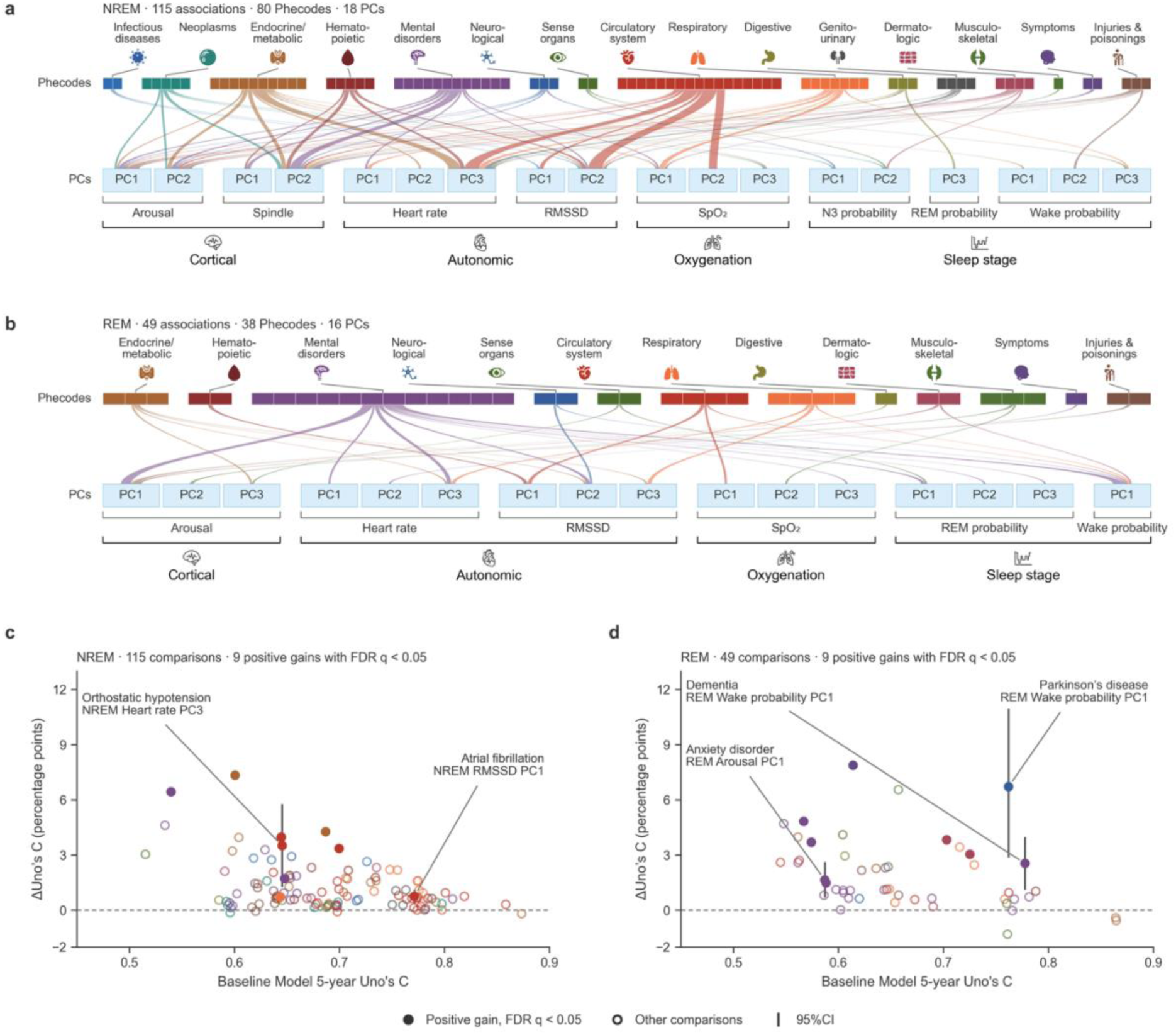
Incident disease associations and exploratory incremental discrimination of response axes in MGH. Significant incident disease associations for NREM (a; 115 associations, 80 Phecodes, 18 response axes) and REM (b; 49 associations, 38 Phecodes, 16 response axes). Across 28,674 eligible tests covering 683 Phecodes, 188 associations involving 109 Phecodes reached global BH-FDR q < 0.05. The diagrams show 164 associations involving Phecodes with assigned disease categories; 24 associations involving uncategorized Phecodes are not shown in this figure. Ribbon color indicates disease category, and width represents the number of significant associations between each response axis and that category. Cox models were adjusted for demographic and conventional sleep covariates (Methods). **c,d,** Exploratory incremental discrimination for the 115 NREM (c) and 49 REM (d) associations shown above. Each point represents one axis–Phecode pair. The x axis shows the covariate-only model’s five-year truncated Uno’s C. The y axis shows the change after adding the response axis, in percentage points. Estimates were obtained using five-fold cross-validation, with identical participants and folds for both models. Filled points indicate positive gains reaching BH-FDR q < 0.05 across all 188 comparisons; nine are shown in each panel. Open points indicate the remaining comparisons, and colors denote disease categories. Vertical bars show 95% bootstrap confidence intervals for labeled examples; the dashed line marks no change. Pair selection preceded cross-validation in the same cohort, so these estimates remain exploratory and require independent validation. MGH: Massachusetts General Hospital; NREM: non-rapid eye movement; REM: rapid eye movement; PC: principal component.

Several associations showed physiological coherence. Cortical axes were prominently associated with mental disorders (16 of 34 associations), including REM arousal PC1 with anxiety disorder (HR = 0.833 [95% CI, 0.775–0.896]; q = 0.002) and NREM spindle PC1 with major depressive disorder (HR = 0.889 [0.853–0.927]; q < 0.001). Autonomic axes showed 18 associations with circulatory diseases, including NREM heart rate PC3 with congestive heart failure (HR = 1.215 [1.113–1.325]; q = 0.009). Oxygenation axes showed three associations with respiratory diseases, including NREM SpO₂ PC1 with emphysema (HR = 0.642 [0.554–0.743]; q < 0.001).

Cross-system associations were also observed. NREM RMSSD PC2 was associated with chronic renal failure (HR = 1.269 [1.152–1.397]; q = 0.003), NREM heart rate PC3 with respiratory failure (HR = 1.363 [1.166–1.594]; q = 0.028) and NREM SpO₂ PC2 with other specified cardiac dysrhythmias (HR = 1.208 [1.114–1.310]; q = 0.006). Atrial fibrillation incidence was associated with both autonomic and oxygenation axes: NREM heart rate PC3 (HR = 1.129 [1.060–1.202]; q = 0.035), NREM RMSSD PC1 (HR = 0.875 [0.814–0.941]; q = 0.048) and NREM SpO₂ PC2 (HR = 1.217 [1.110–1.334]; q = 0.012).

Distinct PCs from the same signal showed different disease-category profiles. Among the REM RMSSD axes, PC1 was associated with atrial fibrillation (HR = 0.805 [0.730–0.889]; q = 0.010), whereas PC2 was associated with mild cognitive impairment (HR = 1.311 [1.158–1.485]; q = 0.011).

Some incident-disease associations differed between matched NREM and REM axes. Higher NREM heart rate PC3 scores were associated with a higher incidence of orthostatic hypotension (HR = 1.33 [95% CI, 1.18–1.49]; q = 0.003), whereas REM scores were not (HR = 0.98 [0.84–1.15]; q = 0.96). Conversely, REM heart rate PC3 scores were associated with a lower incidence of mild cognitive impairment (HR = 0.78 [0.69–0.89]; q = 0.048), whereas NREM scores were not (HR = 1.05 [0.94–1.16]; q = 0.83). Similarly, REM wake-probability PC1 was associated with a lower incidence of dementia (HR = 0.64 [0.53–0.77]; q = 0.003), whereas the NREM axis was not (HR = 0.97 [0.87–1.09]; q = 0.92), despite nearly identical NREM and REM temporal shapes (cosine similarity, 0.98). These REM-specific associations were observed even though REM sleep contributed fewer respiratory events than NREM sleep (median, 27 [IQR, 18–41] vs 97 [57–155] per participant).

### 9. Exploratory analysis suggests incremental discrimination for selected outcomes

To explore whether the disease-associated response axes provided incremental predictive information beyond demographic and conventional sleep measures, we compared five-year truncated Uno’s C between baseline models and models additionally including each response axis using five-fold cross-validation (Fig. 6c,d; ‘Exploratory evaluation of incremental prognostic discrimination’ in Methods). Among the 188 axis–phecode associations identified in MGH, 175/188 showed positive ΔUno’s C, of which 21 survived BH-FDR correction (q < 0.05; 9 NREM and 12 REM). Among the 164 associations with categorized phecodes, 156 showed positive gains and 18 survived BH-FDR correction, with 9 in each sleep background. In REM sleep, wake-probability PC1 increased Uno’s C for Parkinson’s disease from 0.762 to 0.829 (ΔUno’s C = 0.067 [95% CI, 0.029–0.110]; q = 0.023) and for dementia from 0.778 to 0.803 (ΔUno’s C = 0.025 [0.011–0.040]; q = 0.015). In NREM sleep, spindle PC2 increased Uno’s C for acidosis from 0.601 to 0.674 (ΔUno’s C = 0.073 [0.035–0.109]; q = 0.007), whereas RMSSD PC1 increased Uno’s C for atrial fibrillation from 0.771 to 0.779 (ΔUno’s C = 0.007 [0.004–0.011]; q = 0.007). Because association selection preceded cross-validation using the same MGH outcomes, these estimates are exploratory and require independent predictive validation.

## Discussion

Stress tests are utilized in several medical conditions, including testing cardiac reserve, bronchial hypersensitivity and glucose handling. Sleep stressors include deprivation, forced circadian mismatch and transient perturbations such as apnea and periodic limb movements. Here, T-MOSS characterizes multi-organ responses to recurrent stressors during sleep, representing a new dimension of sleep physiology. Using respiratory events as the anchor, we represented cortical, autonomic, oxygenation and sleep-stage responses with 42 response axes during NREM and REM, derived from four community-based cohorts (Fig. 2). Half of these axes (21 of 42) were associated with all-cause mortality in the community-based cohorts, and five were replicated in an independent clinical cohort (Fig. 4). In the same clinical cohort, the axes were associated with a broad spectrum of prevalent (Fig. 5) and incident (Fig. 6) diseases. Conventional overnight summaries captured the axes only partially (Fig. 3). Together, these results offer a framework for investigating heterogeneity in sleep physiology and disease risks.

### T-MOSS defines response-based dimensions of sleep physiology

Recurrent respiratory events provide repeated observations of how an individual responds to a similar physiological perturbation. Averaging across these observations reduces event-level fluctuations while preserving systematic response characteristics (Fig. 1). T-MOSS expresses each response relative to the individual’s own physiology during the same sleep stage. This places heterogeneous physiological signals on a common standardized scale, so response patterns can be compared across individuals. The multi-organ response profiles and their cross-signal similarity structure were consistent across the four community-based cohorts, with correlations between cohort-specific similarity matrices of 0.869–0.988 for NREM and 0.962– 0.997 for REM (Fig. 2c). This consistency suggests that respiratory events evoke a broadly shared, coordinated response across physiological systems, in line with the view that physiological systems during sleep interact as a network^15^. The response axes were also reproducible, with a median axis similarity of 0.983 (IQR, 0.968–0.992) across development cohorts. Inter-individual differences therefore mainly shift where individuals are positioned along these response dimensions, whereas the dimensions themselves remain largely shared. This property allowed us to derive a single frozen coordinate system in the community-based cohorts and carry it forward, without refitting, to the phenotypic analyses and to an independent clinical cohort.

Autonomic and hemodynamic responses to respiratory events show individual differences and are relatively well described, but there are also reports assessing fine-grained cortical responses to respiratory change beyond arousals. Quiet breathing evokes a reproducible sequence of cortical potentials during wakefulness, including a pre-inspiratory component ∼300 milliseconds before inspiration and several post-inspiratory peaks ≤3 seconds after. These responses persist during N2, N3 and REM sleep, in which they show a simplified morphology resembling K-complexes and co-occur with increased spindle-range activity.^16^ The respiratory cycle-related EEG change (RCREC) method uses the first 3 hours of nocturnal sleep, dividing nonapneic respiratory cycles into 4 segments and, for each, computing mean EEG power within delta, theta, alpha, sigma and beta frequency ranges.^17^ Pre/post tonsillectomy differences and associations with multiple sleep latency test results have been described.^17,18^

### Response axes capture inter-individual variation in temporal patterns, and the same pattern can carry different information during NREM and REM sleep

Our results showed that the health relevance of sleep is related not only to the frequency and cumulative burden of stressor events, but also to how different physiological systems respond to these events. The response axes were only partially correlated with AHI, T90 and arousal index (Fig. 3), and they were associated with mortality and disease outcomes after adjustment for these measures. Previous event-level response measures, such as ΔHR, summarized a single signal with a single scalar^7,19^. T-MOSS further identified distinct temporal dimensions of NREM heart rate responses: PC2 captured response reactivity, with higher scores associated with lower mortality risk, whereas PC3 captured response timing, with higher scores associated with greater mortality risk. These distinct temporal dimensions would not be fully captured by a single amplitude-based measure.

Sleep stage contributed a further source of variation. Matched NREM and REM axes had nearly identical temporal shapes, yet individual scores were only modestly correlated between stages, indicating that the same response pattern was expressed to different degrees in NREM and REM sleep. In joint Cox models including both stage-specific scores, mortality associations differed between NREM and REM for three of 16 matched axes: heart rate PC3, wake probability PC3 and REM probability PC1 (‘Response axes are associated with all-cause mortality independent of conventional sleep metrics’ in Results). In MGH, higher NREM heart rate PC3 scores were associated with a higher incidence of orthostatic hypotension, whereas REM scores were not (‘Response axes are prospectively associated with incident disease’ in Results). Conversely, REM heart rate PC3 scores were associated with a lower incidence of mild cognitive impairment, whereas NREM scores were not. Similarly, wake probability PC1, whose NREM and REM axes were nearly identical in shape, was associated with a lower incidence of dementia only for REM axes. These REM-specific associations emerged even though REM scores were estimated from fewer respiratory events than NREM scores and were therefore less reliable. They may partly reflect established differences in autonomic regulation, respiratory control and arousability between NREM and REM sleep^20–25^.

### Response axes carry mortality-related information beyond conventional sleep metrics

The response PC axes associated with mortality include the higher-order temporal profile, i.e., when and how the response unfolds over time. As shown in Fig. 2a, higher NREM arousal PC2 score reflected a broader and later response peak, which was positively associated with increased mortality risk (HR = 1.214 [95% CI, 1.071–1.376]). Higher NREM spindle PC2 score reflected an earlier and narrower response peak and a larger response magnitude, which were negatively associated with mortality risk (HR = 0.830 [0.741–0.930]). These findings suggest that the higher-order temporal profile of cortical responses to respiratory events may carry prognostic information that is not captured by response amplitude alone in current approaches.

Four of the five replicated axes associated higher mortality risk with attenuated responses (Fig. 4b), including weaker spindle modulation, a smaller post-event rise in RMSSD, a shallower standardized desaturation and a lower, delayed arousal response. The SpO₂ direction contrasts with burden-based metrics, in which greater cumulative desaturation indicates higher risk^26,27^, yet the SpO₂ PC1 association persisted after additional adjustment for hypoxic burden (community-based cohort: pooled HR = 0.94 [0.90–0.99]; P = 0.017; MGH: HR = 0.86 [0.77–0.96]; P = 0.007; Extended Data Fig. 5). Because the response is standardized against the variability of stage-matched background SpO₂, the residual variation beyond AHI and hypoxic burden may partly reflect less stable background oxygenation. Whether these attenuated responses reflect reduced physiological reserve or markers of prevalent disease remains to be determined in future investigations.

### Response axes are broadly associated with diseases within and across organ systems

The PheWAS analyses revealed associations (Figs. 5 and 6). NREM arousal PC1 showed the broadest prevalent PheWAS profile, with 59 associations across 11 disease categories. These included nonspecific indicators of poorer health, such as malaise and fatigue, which may reflect general health status. This pattern is consistent with reports of multidimensional health markers spanning organ systems, physical function and multimorbidity^28,29^. By contrast, NREM SpO₂ PC2, characterized by a delayed desaturation response, showed a disease-focused profile. Cardiac rhythm disorders accounted for all three prevalent associations and three of four incident associations, including incident atrial fibrillation (HR = 1.22 [95% CI, 1.11–1.33]; Figs. 5a and 6a), consistent with evidence linking nocturnal desaturation and apnea-related autonomic fluctuations to atrial fibrillation^30,31^.

Several axes showed associations extending beyond their own physiological system. Higher NREM spindle PC2 scores, reflecting an earlier, larger and narrower spindle response, were associated with lower dementia incidence (HR = 0.81 [0.73–0.91]; Fig. 6a), consistent with reports linking altered spindle activity to cognitive impairment^32,33^. Its associations extended to autonomic conditions, with lower incidence of orthostatic hypotension (HR = 0.73 [0.65–0.82]), syncope and constipation. Similarly, NREM heart rate PC3, reflecting a later and broader heart-rate response, was associated with incident heart failure as well as related renal and pulmonary phenotypes.

An association with Parkinson’s disease emerged in REM response. Higher REM wake-probability PC1 scores, reflecting a larger and broader increase in wake probability following respiratory-event termination, were associated with lower incidence of Parkinson’s disease (HR = 0.58 [0.43–0.78]) and dementia (HR = 0.64 [0.53–0.77]; Fig. 6b). Its associations also extended, mostly at nominal significance, to several phecodes related to prodromal Parkinson’s disease, such as anxiety, hypotension and constipation^34^. Given that brainstem networks regulating REM sleep and arousal are involved early in synucleinopathies^35,36^, this association raises the possibility that event-related REM sleep-wake dynamics capture aspects of neurodegenerative vulnerability.

These findings suggest that the response axes capture physiological variation with differing clinical breadth. Broadly associated response axes may therefore serve as integrative markers of health, whereas disease-focused response axes may provide useful starting points for investigating specific pathophysiology.

### Toward response-based sleep phenotyping

With respiratory events as the anchor, T-MOSS supports phenotyping of sleep apnea as a heterogeneous disorder, in which individuals with similar AHI can show different responses across organ systems. In exploratory analyses, 21 of the 188 incident associations showed incremental discrimination beyond demographic and conventional sleep measures after BH-FDR correction. For example, REM wake-probability PC1 improved discrimination for Parkinson’s disease (ΔUno’s C = 0.067) and dementia (ΔUno’s C = 0.025). Future longitudinal and interventional studies are needed to address four questions: whether these response phenotypes are stable or modifiable, whether they change with treatment such as positive airway pressure therapy, whether such changes relate to clinical outcomes, and whether the phenotypes can identify individuals most likely to benefit from specific interventions.

T-MOSS also complements more holistic PSG-derived representations, such as brain age and foundation-model embeddings^13,37^. These representations can capture rich information across multiple physiological systems, but their latent dimensions can be difficult to map back to specific signals and temporal patterns. T-MOSS provides separable and potentially interpretable axes that retain physiological and temporal granularity, and each axis may reflect distinct underlying processes. For example, delayed NREM arousal timing may arise from a higher arousal threshold, delayed mechanical airway reopening or other physiological factors^38,39^.

Importantly, the T-MOSS framework is compatible with other events as the anchor, such as cortical arousals, periodic limb movements, and sleep stage transitions, while the response set can be extended to additional signals such as EEG spectral power, functional connectivity, and instantaneous blood pressure. Axes derived from oximetry and heart rate could, in principle, be computed from home sleep apnea tests and wearable devices. Their transfer to reduced-channel recordings, where event detection and sleep staging may be less accurate, will require dedicated validation. Whether the response axes change with treatment, for example, with positive airway pressure therapy, and whether such changes relate to clinical outcomes also remain to be determined.

### Limitations

Our study has several limitations. First, the analyses were observational, and residual confounding by medications, comorbidity burden, health-care utilization, and socioeconomic circumstances cannot be excluded. Second, the development cohorts consisted predominantly of older adults, and the clinical evaluation was performed at a single referral center in a middle-aged population, where the incremental discrimination analyses also used the same outcomes for association selection. Validation in younger populations and across multiple clinical centers will be required to establish generalizability and prognostic performance. Third, response profiles were derived from a single night with AI-detected annotations and pooled apnea types and hypopnea; multi-night recordings and event-type-specific analyses would clarify the stability and specificity of the axes (Extended Data Figs. 6–8). Although AI enables consistent, large-scale annotation, the performance varies with demographics and recording conditions. Errors in event detection or temporal localization could accumulate, such as using imprecisely located apnea as the anchor and imprecisely located arousal as the response.

In summary, sleep physiology and disease risks are characterized not only by how frequently stressors occur or how much cumulative burden they produce, but also by how multiple organ systems respond to those stressors. T-MOSS provides an interpretable, reproducible, and clinically relevant framework for investigating the heterogeneous relationships between sleep and health.

## Methods

### Sleep Cohorts

We used four community sleep studies as development cohorts and a clinical sleep study for this analysis. The inclusion criteria were (1) ≥18 years old at the sleep study; (2) time in bed ≥ 5 hours; and (3) for clinical cohorts, being a diagnostic sleep study. The detailed demographic summary for each cohort is shown in Extended Data Table 1.

#### The Sleep Heart Health Study (SHHS)^40,41^

is a prospective, community-based cohort study designed to investigate the associations between sleep-disordered breathing (SDB) and cardiovascular and neurocognitive outcomes. Between 1995 and 1998, SHHS recruited 6,441 middle-aged and older adults from existing epidemiological cohorts at 11 sites across the United States, forming the baseline cohort (SHHS 1). Baseline assessments included in-home polysomnography (PSG) and standardized health questionnaires. The primary endpoint evaluated was all-cause mortality. Mortality status was ascertained using multiple concurrent methods, including periodic follow-up interviews, annual questionnaires or telephone contact with participants or next of kin, surveillance of local hospital records and community obituaries, and linkage to the Social Security Administration Death Master File. By April 1, 2006, 1,047 deaths had been confirmed.

#### The Osteoporotic Fractures in Men Study (MrOS)^42–44^

is a prospective, community-based cohort study of older males (65 years and above) across multiple clinical centers to examine associations between sleep disorders and health outcomes, including fractures and mortality. Approximately 2,874 participants underwent in-home PSG. Participants were followed up through 2016 (end of Visit 4). Reported deaths through 2018, including the causes, were confirmed by a centralized review of death certificates. We used the death status at the end of Visit 4, the last visit at which cognitive status was obtained. To ascertain death, participants were contacted every 4 months via postcard to determine vital status. Next of kin were contacted in cases of nonresponse. The MrOS dataset is available on request from MrOS Online (https://mrosonline.ucsf.edu).

#### The Multi-Ethnic Study of Atherosclerosis (MESA)^45^

is a prospective, community-based cohort study of middle-aged and older adults investigating factors associated with the development of subclinical cardiovascular disease and the progression from subclinical to clinical cardiovascular disease. Between 2010 and 2013, 2,237 participants were also enrolled in a Sleep Exam (MESA Sleep), which included full overnight unattended polysomnography, 7-day wrist-worn actigraphy, and a sleep questionnaire. The objectives of the sleep study are to understand how variations in sleep and sleep disorders differ across gender and ethnic groups and how they relate to measures of subclinical atherosclerosis. The participants were followed up on until 2018. All-cause mortality was ascertained using death certificates from hospitals. The cause of death, including CVD, was classified by two physicians independently.

#### The Study of Osteoporotic Fractures (SOF)^46^

is a prospective, community-based cohort study of older females investigating risk factors for fractures. A subset underwent PSG at Visit 8 to measure sleep-disordered breathing. Visit 9 provided follow-up data. All-cause mortality was ascertained by contacts every 4 months and confirmed with death certificates. Four clinics individually collect SOF mortality data, and a State Registered Certificate of Death is also submitted to the Coordinating Center. The SOF dataset is available on request via SOF Online (https://sofonline.ucsf.edu).

Massachusetts General Hospital (MGH) clinical cohort is a site under the Human Sleep Project (HSP) dataset^47^. The clinical PSG data were collected from MGH and de-identified, and include an attended polysomnography montage, technician-generated clinical annotations, and linked electronic health record (EHR).

### PSG signal processing

To enable large-scale discovery and account for human bias, we used human-performance AI models and analytics to extract features. High-density sleep stage probabilities were obtained from U-Sleep^48,49^ with a sampling rate of 2 Hz using EEG and EOG. Respiratory events (obstructive/central/mixed apnea and hypopnea) and arousals were obtained from the Complete Artificial Intelligence Sleep Report (CAISR)^50^. Spindles were detected using LUNA^51^. Heart rate and successive differences between inter-beat intervals (RMSSD) were derived from ECG using neurokit2^52^. RMSSD was calculated using 10-s windows in 1-s steps to achieve event-locked analysis. SpO_2_ was obtained from pulse oximetry from PSG, sampled at 1 Hz. Overall, arousal, spindle, RMSSD, and SpO_2_ responses were represented at 1 Hz, heart rate at 10 Hz, and sleep-state probabilities at 2 Hz.

Overall, 14 signal-sleep-stage responses were analyzed, including 8 NREM and 6 REM signals. Spindle probability and N3 probability were only evaluated in NREM.

### Construction of T-MOSS response profiles

For each participant, the termination of each respiratory event (obstructive, central or mixed apnea, or hypopnea) served as the temporal anchor (t = 0). Each event was assigned to either NREM or REM sleep based on the predominant sleep state within its 35-s response window. For windows spanning multiple sleep states, assignment required the corresponding stage to account for more than 50% of the window duration.

For each recording and each respiratory event, physiological signals were extracted from 5 s before to 30 s after event termination (*t* = 0). Event-anchored segments were aligned at *t* = 0 and averaged to obtain participant-level response curves. Binary spindle and arousal tracks (overlapping with time bins = 1; otherwise = 0) were represented as occupancy probabilities, such that each time bin reflected the proportion of events with spindle or arousal occurrence at that time point. All other physiological signals were represented as time-locked average curves at their respective sampling rates described above.

To account for each participant’s background sleep physiology, we generated 2,000 reference averages for each participant, separately for REM and NREM sleep. In each iteration, independently of respiratory-event timing, we randomly sampled as many reference windows as there were respiratory events contributing to the observed response, with each reference window lying entirely within the corresponding sleep stage. The sampled windows were averaged, and the pointwise mean, *b_i_*(*t*), and standard deviation (SD), *s_i_*(*t*), across the 2,000 reference averages defined the null mean and SD at each signal-specific time index. The observed participant-level response curve, *X_i_*(*t*), was subsequently standardized using the null mean and SD. The resulting normalized curve *Z_i_*(*t*) = [*X_i_*(*t*) − *b_i_*(*t*)]/*s_i_*(*t*) therefore represents the individual-level deviation from the baseline physiology at each time point in units of the variability of the matched reference.

Overall, we extracted 14 responses (8 NREM and 6 REM) including arousal probability, spindle probability, heart rate, RMSSD, SpO₂, wake probability, N3 probability and REM probability (spindle and N3 probability were not analyzed in REM). These responses may serve as proxies for distinct processes engaged at respiratory-event termination: arousal probability for cortical activation, spindle probability for thalamocortical sleep stability, heart rate for cardiac autonomic activation, RMSSD for cardiac vagal activity, SpO₂ for oxygenation, and wake, N3 and REM probability for shifts in sleep state and depth. We grouped these physiological responses into four domains according to their signal origin: cortical responses (arousal and spindle probability), autonomic responses (heart rate and RMSSD), oxygenation responses (SpO₂) and sleep-stage responses (wake, N3 and REM probability). This organization was used throughout the subsequent analyses.

We used functional cosine similarity to evaluate the similarity in temporal patterns across different responses separately for NREM and REM responses. The median similarity was first calculated within each cohort. Agreement of the similarity structure across cohorts was evaluated by comparing the off-diagonal pairwise similarities between cohort-specific matrices.

### Derivation of low-dimensional response axes using functional principal component analysis

Functional principal component analysis (FPCA)^53^ was applied separately to each response to extract low-dimensional representations. Before FPCA, individual response curves were smoothed using penalized cubic B-splines with a second-derivative roughness penalty^54^. The smoothing parameter *λ_s_* was selected using generalized cross-validation (GCV) via a two-step grid search. The initial search evaluated 11 logarithmically spaced *λ* values from 10^−4^to 10^6^, followed by a refined search over 20 logarithmically spaced values centered on the optimal value from the coarse search. The grid searches were performed on the training set, and the smoothing parameters were fixed on the validation set.

For each response, cohort-specific mean and covariance functions were estimated from the smoothed response curves on the smoothed curve *Z̃*(*t*). For cohort *d*, with *n_d_* participants, the mean function was defined as

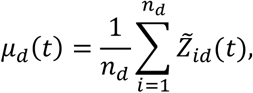

and the covariance function as

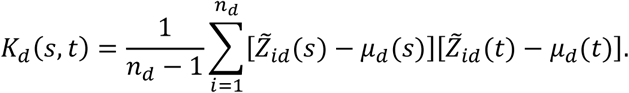

where *s* and *t* denote two time points within the predefined time window. To give equal weight to SHHS, MrOS, MESA and SOF, the mean and covariance functions were defined as

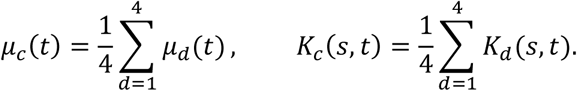

The eigenfunctions *φ_k_*(*t*) were obtained by solving

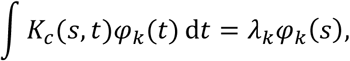

where *λ_k_* denotes the eigenvalue corresponding to the variance captured by the kth functional principal component (PC), with *λ*_1_ ≥ *λ*_2_ ≥ ⋯. The first three PCs were retained for each signal–sleep-stage combination, yielding 42 response axes. Participant-specific PC scores were calculated by projection onto the corresponding eigenfunctions,

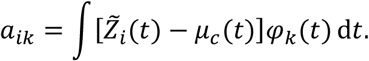

To inspect the variation direction of PCs, component-specific perturbation functions were defined as

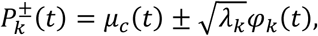

representing a 1-SD displacement from the mean response along the kth response axis. PC scores were winsorized at the pooled 1st and 99th percentiles across the four community cohorts and z-scored using the corresponding pooled mean and standard deviation. The smoothing parameters, eigenfunctions, axis orientations, winsorization thresholds and score-scaling parameters were fixed before external validation.

### Cross-cohort reproducibility of the response axes

Cross-cohort reproducibility was evaluated using leave-one-cohort-out (LOCO) analyses in the development cohorts. For each response, an FPCA basis was estimated from the pooled three cohorts and compared with an independently estimated FPCA basis from the held-out cohort. The first three components were matched one-to-one using the Hungarian algorithm to maximize absolute functional cosine similarity. This produced 168 matched component comparisons across four held-out cohorts, 14 signal–sleep-state combinations and three components. Uncertainty was evaluated using 2,000 individual-level bootstraps, with participants resampled independently within each cohort and the training and held-out covariance operators re-estimated in each replicate. Reproducibility was summarized using the matched absolute functional cosine similarity.

### Associations with conventional sleep characteristics

Spearman correlations were calculated within each cohort between the 42 axes and age, body mass index (BMI), apnea–hypopnea index (AHI), percentage of total sleep time with SpO₂ below 90% (T90), hypoxic burden, arousal index, total sleep time, sleep efficiency, NREM percentage and REM percentage. Cohort-specific correlations were transformed using Fisher’s z transformation and pooled by random-effects meta-analysis before transformation back to the correlation scale.

### Phenotypic analysis

#### Survival analysis of mortality risk in community cohorts

In SHHS, MESA, MrOS and SOF, associations between individual PC scores and all-cause mortality were evaluated using Cox proportional hazards models

Models were fitted separately for each response axis and adjusted for age, sex, race, BMI, AHI, total sleep time, T90, arousal index and the sleep-stage percentage corresponding to the response axis. Sex was omitted from models in the single-sex MrOS and SOF cohorts. Robust (Huber-White sandwich) standard errors^55^ were used to accommodate departures from the PH assumption, yielding valid estimates of the time-weighted average hazard ratio (HR) if PH was not strictly met. Results are reported as HR with 95% confidence intervals (CIs). HRs are reported per 1-SD higher axis score, with the SD fixed to the pooled development cohorts.

For meta-analysis, cohort-specific estimates were pooled using restricted maximum-likelihood (REML) random-effects meta-analysis, and between-cohort heterogeneity was quantified using the I^2^ statistic. Multiple testing across the 42 response axes was controlled using the Benjamini-Hochberg false discovery rate (BH-FDR) procedure^56^, with statistical significance defined as q < 0.05.

#### Nonlinearity of PC score–mortality associations

was evaluated using three-knot restricted cubic splines, with knots placed at the pooled 10th, 50th and 90th percentiles of each standardized PC score. Cohort-specific spline coefficients were combined using random-effects multivariate meta-analysis, and departure from linearity was evaluated using a 1-degree-of-freedom Wald test of the pooled nonlinear spline term. Effect modification by sex was assessed in SHHS and MESA by adding an axis × sex interaction term to each model; interaction P values were corrected across the 42 axes using BH-FDR.

For signals evaluated in both backgrounds, differences between NREM and REM in log HR(*β_NREM_* − *β_REM_*) were tested using Wald z-tests and pooled across cohorts using REML meta-analysis, with BH-FDR correction across 16 matched pairs.

#### External projection of response axes to the MGH cohort

MGH responses were constructed using the same processing and normalization as in the community cohorts. The resulting MGH response curves were projected onto the frozen eigenfunctions derived from the development cohorts. The resultant PC scores were winsorized and standardized using the corresponding thresholds, means and standard deviations estimated in the development cohorts. The FPCA basis, score transformations and axis orientations were fixed before evaluation of MGH outcomes.

#### External validation of mortality associations in MGH

The response axes that survived BH-FDR correction in the community-cohort mortality analysis were prespecified for external evaluation in MGH. For each axis, a Cox PH model was fitted to test its association with all-cause mortality, adjusting for the same demographic and conventional sleep covariates used in the development cohorts. Statistical significance within the prespecified validation family was controlled using BH-FDR.

#### Phenome-wide association study (PheWAS)

In MGH, we performed PheWAS to examine associations between the 42 T-MOSS response axes and prevalent disease phenotypes. We used all diagnostic codes (International Classification of Diseases, ninth revision (ICD-9) and International Classification of Diseases, tenth revision (ICD-10)) and their timestamps. These codes were mapped to phecodes^57^, which is a hierarchical system of 1,868 disease categories designed for PheWAS. The timestamp of each phecode was defined as the earliest among its corresponding ICD codes. Phecodes directly overlapping the apnea diagnoses were excluded (phecode 327.3, 327.31, 327.32). For each phecode, participants with a recorded diagnosis before PSG were classified as cases, whereas those without a recorded diagnosis before PSG were treated as controls. Phecodes with ≤ 20 cases were excluded from analysis. For each eligible phecode, logistic regression was used to test its association with each response axis, adjusting for age, sex, race, BMI, total sleep time, AHI, T90, arousal index and the sleep-stage percentage corresponding to the response axis. Continuous sleep covariates (AHI, total sleep time, T90, arousal index and sleep-stage percentage) were z-standardized. Odds ratios (ORs) are reported per 1-SD higher axis score, with the SD fixed to the pooled development cohorts. Multiple testing across all successful response axis–phecode tests was controlled using BH-FDR.

We also performed a PheWAS to examine prospective associations between the 42 T-MOSS response axes and incident diseases in MGH using Cox PH models. Models were fitted separately for each response axis-phecode pair and adjusted for the same covariates as in the PheWAS. HRs were reported per 1-SD increase in the response-axis score. For each phecode, follow-up time was calculated from the date of the PSG to the date of the first recorded diagnosis for cases or to the censoring date (the date of the last documented clinical encounter in the EHR) for non-cases. Participants who received the corresponding diagnosis after PSG were classified as incident cases. We excluded participants whose time variable was within 7 days of the sleep visits to avoid trivial associations. Multiple testing across all 28,674 tests was controlled using BH-FDR.

#### Exploratory evaluation of incremental prognostic discrimination

For response axis–phecode pairs identified in the MGH incident-disease analyses, incremental prognostic discrimination was evaluated by comparing a covariate-only survival model with the corresponding model additionally including one T-MOSS response axis. Both models were evaluated in identical participants using five-fold cross-validated out-of-fold predictions.

Discrimination was measured using Uno’s concordance statistic (Uno’s C-index)^58^ truncated at 5 years. Paired differences between the base and augmented models were estimated using 2,000 participant-level bootstrap resamples of the out-of-fold predictions. Because candidate response axis–phecode pairs were selected from the same MGH incident-disease analyses before cross-validation, these analyses were considered exploratory.

### Ethics

Written consent was obtained in each cohort. The study protocol was reviewed and approved by the Institutional Review Board at Beth Israel Deaconess Medical Center (IRB# 2025P000680) and the Committee for the Protection of Human Subjects at the University of Texas Health Science Center at Houston (IRB# HSC-SBMI-25-0007).

## Author Contributions

JF – study design, methodology, formal analysis, writing – original draft, and writing – review & editing; HS – conceptualization, study design, methodology, supervision, and writing – review & editing; RJT and LC – conceptualization, study design, supervision, and writing – review & editing; MBW, JMM, and GQZ– supervision, writing – review & editing. YL, KS, SR, XL, and QX: writing – review & editing;

## Data Availability

The individual-level source data underlying this study are not publicly redistributed by the authors because they are subject to cohort-specific governance and data-use restrictions. Investigators should request access through the original cohort data-access mechanisms, subject to approval.

## Acknowledgments

The authors thank all participants and staff of MESA, SHHS, MrOS, and SOF cohorts for their essential contributions. The Osteoporotic Fractures in Men (MrOS) Study is supported by National Institutes of Health funding. The following institutes provide support: the National Institute on Aging (NIA), the National Institute of Arthritis and Musculoskeletal and Skin Diseases (NIAMS), the National Center for Advancing Translational Sciences (NCATS), and NIH Roadmap for Medical Research under the following grant numbers: U01 AG027810, U01 AG042124, U01 AG042139, U01 AG042140, U01 AG042143, U01 AG042145, U01 AG042168, U01 AR066160, R01 AG066671, and UL1 TR002369. The National Heart, Lung, and Blood Institute (NHLBI) provides funding for the MrOS Sleep ancillary study “Outcomes of Sleep Disorders in Older Men” under the following grant numbers: R01 HL071194, R01 HL070848, R01 HL070847, R01 HL070842, R01 HL070841, R01 HL070837, R01 HL070838, and R01 HL070839.

The Study of Osteoporotic Fractures (SOF) was supported by NIH funding. The NIA provided support under the following grant numbers: R01 AG005407, R01 AR35582, R01 AR35583, R01 AR35584, R01 AG005394, R01 AG027574, and R01 AG027576.

The Sleep Heart Health Study (SHHS) was supported by National Heart, Lung, and Blood Institute cooperative agreements U01HL53916 (University of California, Davis), U01HL53931 (New York University), U01HL53934 (University of Minnesota), U01HL53937 and U01HL64360 (Johns Hopkins University), U01HL53938 (University of Arizona), U01HL53940 (University of Washington), U01HL53941 (Boston University), and U01HL63463 (Case Western Reserve University). The National Sleep Research Resource was supported by the National Heart, Lung, and Blood Institute (R24 HL114473, 75N92019R002).

The Multi-Ethnic Study of Atherosclerosis (MESA) sleep study was funded by NIH-NHLBI R01 HL098433 and NIH-NIA 5R01AG070867. MESA is supported by NHLBI-funded contracts HHSN268201500003I, N01-HC-95159, N01-HC-95160, N01-HC-95161, N01-HC-95162, N01-HC-95163, N01-HC-95164, N01-HC-95165, N01-HC-95166, N01-HC-95167, N01-HC-95168, and N01-HC-95169 from the National Heart, Lung, and Blood Institute, and by cooperative agreements UL1-TR-000040, UL1-TR-001079, and UL1-TR-001420 funded by NCATS.

