## Supplementary Information for "T-MOSS: Temporal responses to recurrent perturbations provide new dimensions of sleep"

### Supplementary Materials

#### Extended Data figures


Extended Data Fig. 1 | Morphological descriptors associated with higher response-axis scores.

Extended Data Fig. 2 | Correlations among response-axis scores in the four community-based cohorts.

Extended Data Fig. 3 | Associations of response axes with all-cause and cardiovascular mortality in the four community-based cohorts.

Extended Data Fig. 4 | Nonlinear associations of two response axes with all-cause mortality.

Extended Data Fig. 5 | Association of NREM $SpO_2$ PC1 with all-cause mortality after additional adjustment for hypoxic burden.

Extended Data Fig. 6 | Within-night split-half reliability of response-axis scores.

Extended Data Fig. 7 | Agreement between response axes and scores derived from AI-based and manual annotations.

Extended Data Fig. 8 | All-cause mortality associations of response axes derived from AI-based and manual annotations.


#### Extended Data tables


Extended Data Table 1. Demographic characteristics of the study cohorts.

Extended Data Table 2. Sleep annotation and physiological response signal extraction parameters.

Extended Data Table 3. Definitions of sleep metrics and mortality variables across cohorts.

| Response | PC | Var. | Abs. dev. | Width | Timing | Persist. | Observed pattern for higher score |
| --- | --- | --- | --- | --- | --- | --- | --- |
| **NREM arousal** | PC1 | 51.5% | **+0.96** | +0.09 | **-0.43** | -0.30 | Greater absolute deviation; earlier peak |
| | PC2 | 24.9% | +0.24 | **+0.65** | **+0.36** | -0.03 | Broader peak; later peak |
| | PC3 | 13.0% | **+0.25** | +0.01 | +0.04 | **+0.49** | Longer persistence; greater absolute deviation |
| **NREM spindle** | PC1 | 61.3% | -0.14 | **+0.35** | +0.00 | **+0.80** | Longer persistence; broader peak |
| | PC2 | 21.7% | **+0.56** | **-0.46** | **-0.58** | -0.15 | Earlier peak; greater absolute deviation; narrower peak |
| | PC3 | 12.1% | -0.20 | **-0.54** | +0.09 | **+0.29** | Narrower peak; longer persistence |
| **NREM heart rate** | PC1 | 53.9% | **+0.35** | +0.21 | -0.05 | **+0.77** | Longer persistence; greater absolute deviation |
| | PC2 | 21.2% | **+0.55** | **+0.48** | -0.19 | -0.23 | Greater absolute deviation; broader peak |
| | PC3 | 13.4% | +0.05 | **+0.21** | **+0.46** | +0.00 | Later peak; broader peak |
| **NREM RMSSD** | PC1 | 68.3% | **+0.68** | +0.28 | -0.14 | **+0.62** | Greater absolute deviation; longer persistence |
| | PC2 | 15.1% | -0.09 | **-0.23** | **+0.55** | +0.19 | Later peak; narrower peak |
| | PC3 | 10.4% | +0.03 | **+0.47** | +0.21 | **-0.19** | Broader peak; shorter persistence |
| **NREM $SpO_2$** | PC1 | 50.8% | **+0.42** | +0.34 | -0.06 | **+0.55** | Longer persistence; greater absolute deviation |
| | PC2 | 27.8% | +0.39 | **-0.31** | **+0.72** | -0.04 | Later peak; narrower peak |
| | PC3 | 17.8% | **+0.51** | +0.35 | -0.14 | **-0.33** | Greater absolute deviation; shorter persistence |
| **NREM N3 prob.** | PC1 | 77.5% | **-0.95** | +0.05 | +0.21 | **+0.86** | Smaller absolute deviation; longer persistence |
| | PC2 | 10.7% | +0.18 | +0.09 | **-0.32** | **+0.21** | Earlier peak; longer persistence |
| | PC3 | 4.3% | +0.04 | **+0.34** | +0.09 | +0.06 | Broader peak |
| **NREM REM prob.** | PC1 | 91.8% | **+0.92** | -0.11 | -0.02 | **-1.87** | Greater absolute deviation; shorter persistence |
| | PC2 | 3.4% | +0.00 | +0.10 | **-0.54** | -0.04 | Earlier peak |
| | PC3 | 2.3% | -0.02 | **-0.62** | +0.02 | +0.02 | Narrower peak |
| **NREM wake prob.** | PC1 | 58.0% | **+1.02** | **+0.32** | -0.02 | +0.23 | Greater absolute deviation; broader peak |
| | PC2 | 18.7% | +0.09 | **-0.53** | **+0.29** | +0.34 | Narrower peak; later peak |
| | PC3 | 14.7% | +0.02 | +0.23 | **+0.51** | **-0.33** | Later peak; shorter persistence |
| **REM arousal** | PC1 | 53.7% | **+0.95** | +0.10 | **-0.52** | +0.01 | Greater absolute deviation; earlier peak |
| | PC2 | 23.4% | +0.28 | **+0.56** | **+0.33** | +0.21 | Broader peak; later peak |
| | PC3 | 11.3% | +0.21 | **-0.17** | +0.11 | **+0.41** | Longer persistence; narrower peak |
| **REM heart rate** | PC1 | 55.2% | **+0.67** | +0.38 | -0.03 | **+0.67** | Greater absolute deviation; longer persistence |
| | PC2 | 17.7% | -0.13 | **-0.29** | **+0.47** | +0.25 | Later peak; narrower peak |
| | PC3 | 13.2% | **+0.24** | **+0.40** | +0.16 | -0.16 | Broader peak; greater absolute deviation |
| **REM RMSSD** | PC1 | 69.0% | **+0.56** | +0.22 | +0.02 | **+0.68** | Longer persistence; greater absolute deviation |
| | PC2 | 14.8% | -0.11 | -0.05 | **+0.59** | +0.12 | Later peak |
| | PC3 | 9.0% | +0.02 | **+0.55** | +0.00 | **-0.17** | Broader peak; shorter persistence |
| **REM $SpO_2$** | PC1 | 61.8% | **+0.78** | **+0.39** | -0.10 | +0.33 | Greater absolute deviation; broader peak |
| | PC2 | 25.3% | +0.15 | **-0.34** | **+0.70** | -0.02 | Later peak; narrower peak |
| | PC3 | 9.7% | +0.19 | **+0.34** | +0.03 | **-0.34** | Broader peak; shorter persistence |
| **REM REM prob.** | PC1 | 73.4% | **+0.97** | +0.27 | -0.03 | **+0.46** | Greater absolute deviation; longer persistence |
| | PC2 | 13.6% | +0.03 | **-0.53** | **+0.42** | +0.29 | Narrower peak; later peak |
| | PC3 | 9.8% | +0.02 | +0.19 | **+0.41** | **-0.30** | Later peak; shorter persistence |
| **REM wake prob.** | PC1 | 59.2% | **+0.98** | **+0.48** | -0.08 | +0.27 | Greater absolute deviation; broader peak |
| | PC2 | 23.3% | +0.12 | -0.25 | **+0.58** | **+0.27** | Later peak; longer persistence |
| | PC3 | 10.1% | -0.02 | **+0.39** | +0.24 | **-0.39** | Broader peak; shorter persistence |

**Extended Data Fig. 1 | Morphological descriptors associated with higher response-axis scores.** Associations between four morphological descriptors and the first three functional principal components (PC1–PC3) are shown for all 14 responses. Components were derived from four community-based cohorts (SHHS, MrOS, MESA and SOF). Var. denotes the percentage of variance explained by each component. Component orientation follows the frozen development-cohorts-derived PC axes used throughout the analyses. Descriptors were calculated from each participant’s normalized response profile, $Z(t)$, from −5 to +30 s relative to respiratory-event termination. Absolute deviation is the mean of $|Z(t)|$ over this window. Width is the log-transformed width of the dominant peak at half prominence. Timing is the latency of the dominant peak. Persistence is the peak-normalized duration for which the response remains in the same direction after the peak, up to +30 s. Peaks were identified after alignment to the dominant response direction, troughs in the original response, such as SpO2, were therefore treated as peaks.

Within each cohort, each standardized descriptor was regressed jointly on the three standardized PC scores for the same response. Models used ordinary least squares with heteroskedasticity-consistent type 3 (HC3) standard errors. Cohort-specific coefficients were pooled using restricted maximum-likelihood random-effects meta-analysis. Each cell reports the pooled coefficient for one PC, conditional on the other two, in s.d. of the descriptor per s.d. higher PC score. Red and blue indicate positive and negative coefficients, respectively, on a common scale from −2 to +2. Bold coefficients indicate $q < 0.05$ after BH-FDR correction across 12 tests (3 PCs × 4 descriptors) within each response. For each component, the rightmost column summarizes up to two significant descriptors with the largest absolute coefficients. These summaries characterize morphological associations and do not indicate physiological mechanisms.

MESA: Multi-Ethnic Study of Atherosclerosis; MGH: Massachusetts General Hospital; MrOS: Osteoporotic Fractures in Men Study; NREM: non-rapid eye movement; REM: rapid eye movement; SHHS: Sleep Heart Health Study; SOF: Study of Osteoporotic Fractures.

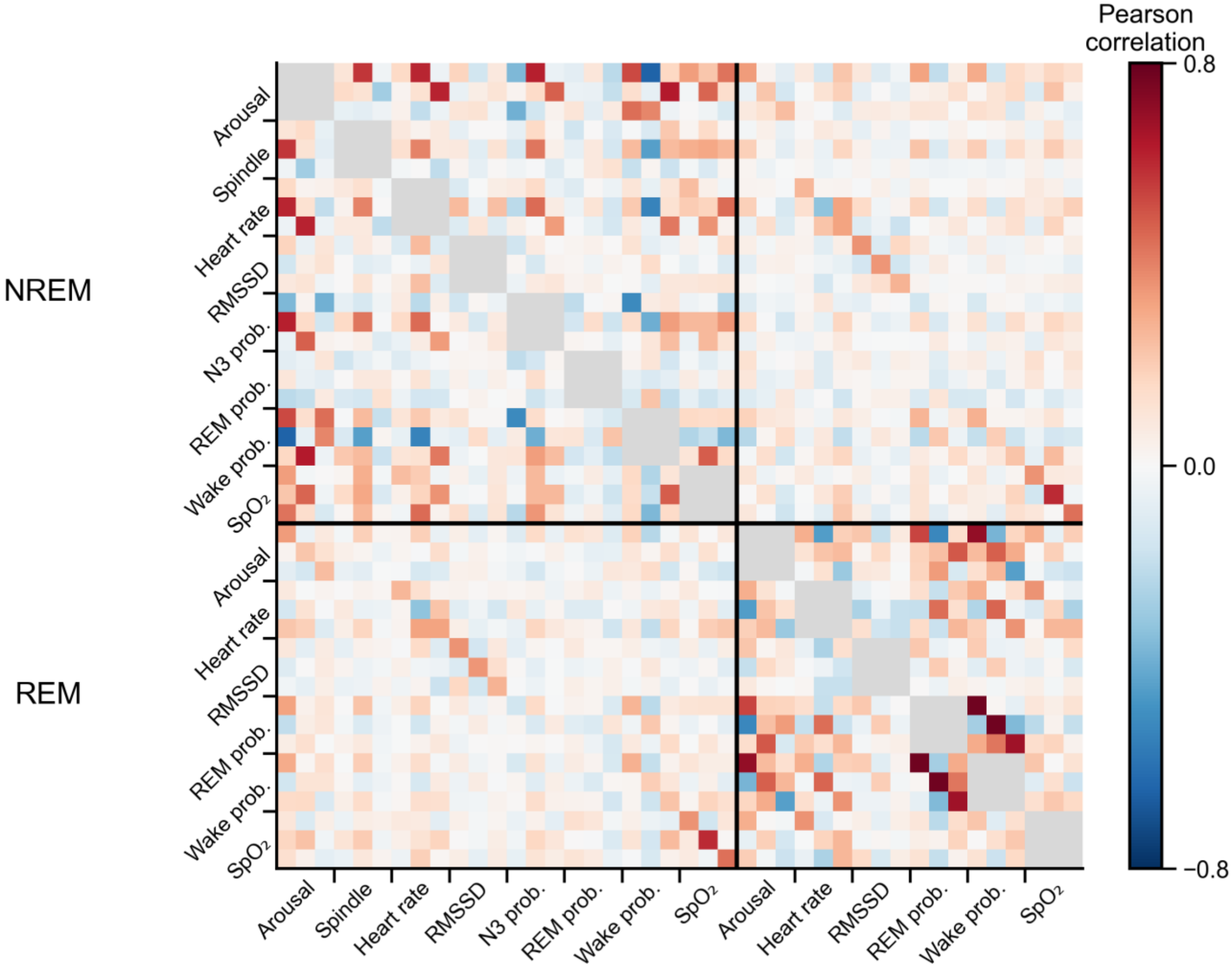


**Extended Data Fig. 2 | Correlations among response-axis scores in the four community-based cohorts.** Pearson correlations among the 42 response-axis scores (PC1–PC3 for each of 14 responses) pooled across the four community-based cohorts. Within each response, PC1–PC3 are ordered from left to right and from top to bottom; black lines separate NREM and REM axes. Grey blocks indicate PCs of the same response, which are approximately uncorrelated by construction. Across the 819 remaining pairs, the median $|r|$ was 0.077 (IQR, 0.034–0.152), and 92.8% of pairs had $|r| < 0.30$.

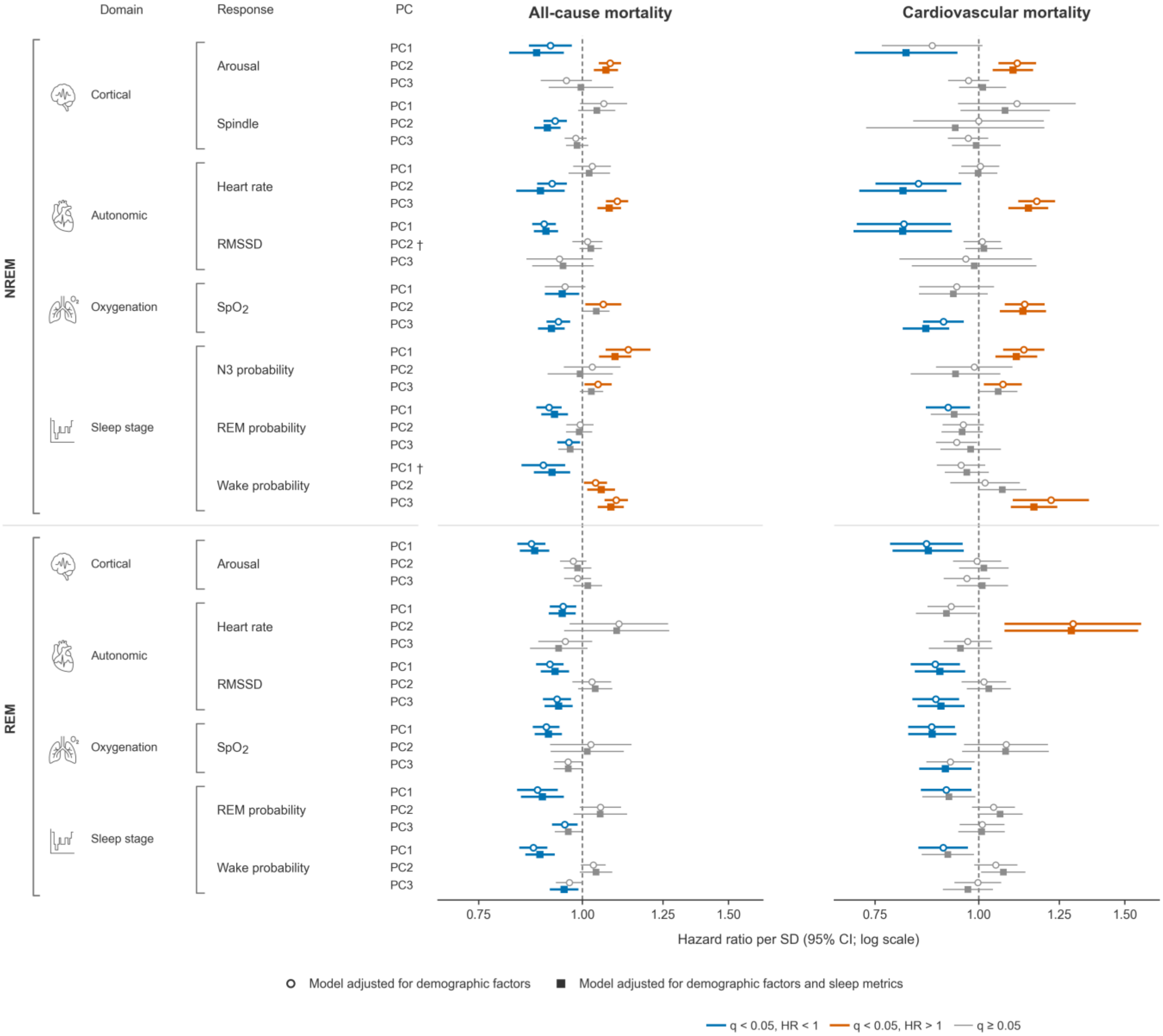



**Extended Data Fig. 3 | Associations of response axes with all-cause and cardiovascular mortality in the four community-based cohorts.** Hazard ratios (HRs) per 1-s.d. increase in score for the 42 response axes, pooled across the four community-based cohorts by random-effects meta-analysis of cohort-specific Cox proportional hazards models. Open circles denote adjustment for age, sex, race and BMI; filled squares denote additional adjustment for AHI, total sleep time, T90, arousal index and the corresponding NREM or REM sleep percentage. Horizontal lines show 95% confidence intervals. Blue (HR < 1) and orange (HR > 1) indicate BH-FDR $q < 0.05$ within each outcome and model; grey indicates $q \geq 0.05$. † Indicates axes that showed evidence of nonlinearity for all-cause mortality in restricted cubic spline analyses. All plotted HRs are from linear models. AHI: apnea-hypopnea index; BMI: body mass index; NREM: non-rapid eye movement; REM: rapid eye movement; RMSSD: root mean square of successive differences; T90: percentage of total sleep time with SpO2 below 90%.

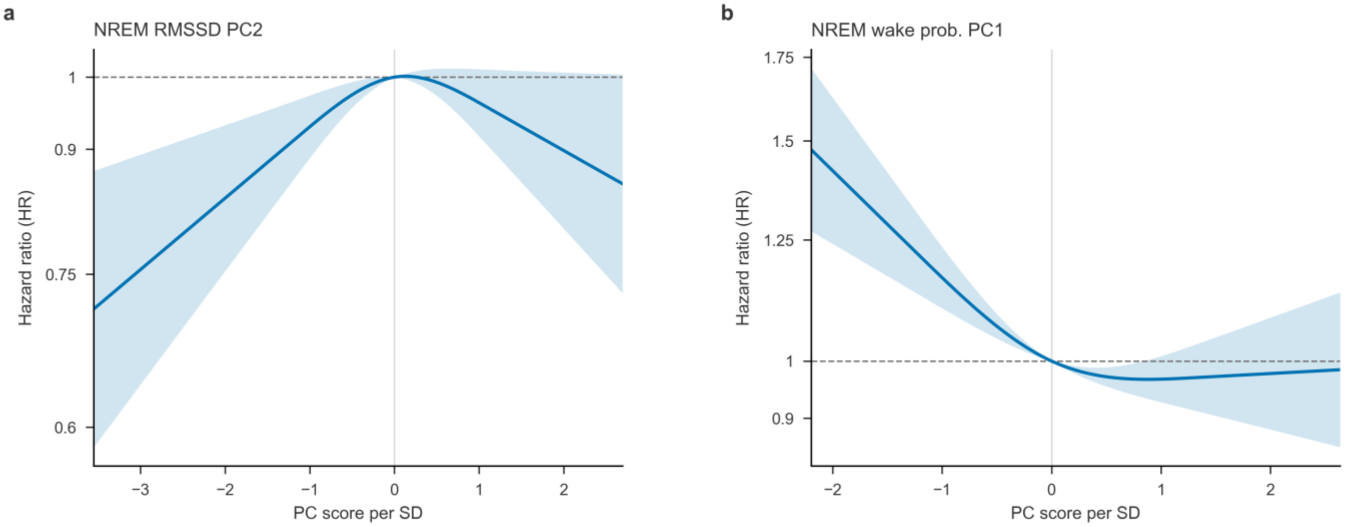


**Extended Data Fig. 4 | Nonlinear associations of two response axes with all-cause mortality.** Dose–response curves showed evidence of nonlinearity for two response axes (BH-FDR-adjusted q for nonlinearity = 0.039 for both). **a,** NREM RMSSD PC2 showed an inverted U-shaped association. **b,** NREM wake-probability PC1 showed decreasing HRs that plateaued at higher scores. Solid curves show pooled hazard ratios (HRs); shaded bands indicate 95% confidence intervals. HRs are shown relative to a score of zero, with all other covariates held constant.

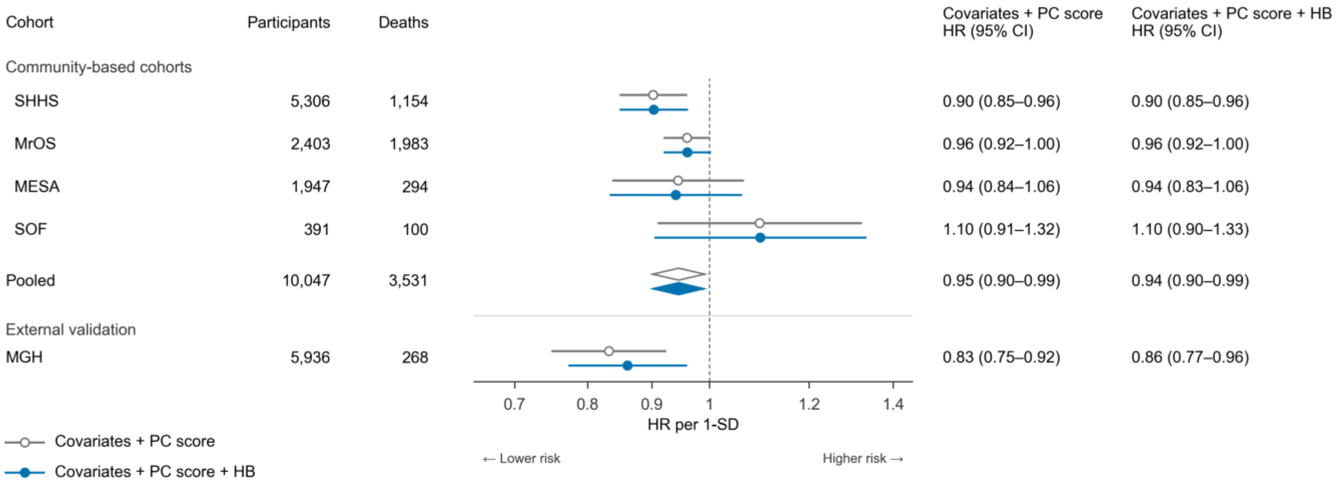

| Cohort | Participants | Deaths | Covariates + PC score HR (95% CI) | Covariates + PC score + HB HR (95% CI) |
| --- | --- | --- | --- | --- |
| Community-based cohorts | | | | |
| SHHS | 5,306 | 1,154 | 0.90 (0.85–0.96) | 0.90 (0.85–0.96) |
| MrOS | 2,403 | 1,983 | 0.96 (0.92–1.00) | 0.96 (0.92–1.00) |
| MESA | 1,947 | 294 | 0.94 (0.84–1.06) | 0.94 (0.83–1.06) |
| SOF | 391 | 100 | 1.10 (0.91–1.32) | 1.10 (0.90–1.33) |
| Pooled | 10,047 | 3,531 | 0.95 (0.90–0.99) | 0.94 (0.90–0.99) |
| External validation | | | | |
| MGH | 5,936 | 268 | 0.83 (0.75–0.92) | 0.86 (0.77–0.96) |



**Extended Data Fig. 5 | Association of NREM $SpO_2$ PC1 with all-cause mortality after additional adjustment for hypoxic burden.** Inverse associations persisted after hypoxic burden (HB) adjustment in the pooled community-based cohorts and the external validation cohort, MGH. Points and error bars show hazard ratios and 95% confidence intervals per 1-SD higher score. Open grey and filled blue symbols indicate covariate-adjusted models without and with additional HB adjustment, respectively. Circles show cohort-specific estimates; diamonds show estimates pooled across the community-based cohorts.

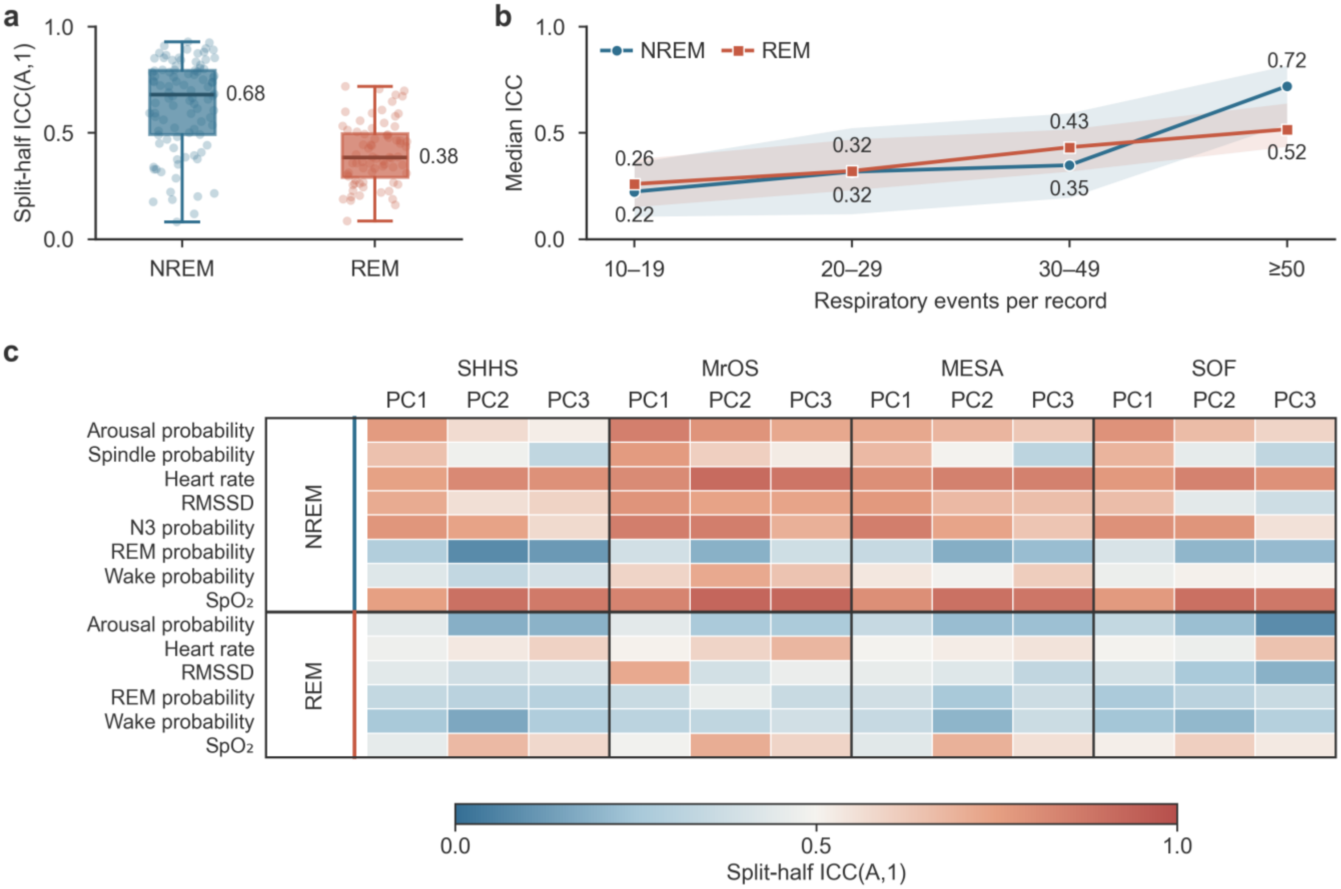



**Extended Data Fig. 6 | Within-night split-half reliability of response-axis scores. a,** Split-half reliability of NREM (96 estimates; 4 cohorts × 8 responses × 3 PCs) and REM response-axis scores (72 estimates; 4 × 6 × 3). Each point represents the median intraclass correlation coefficient (ICC) across 100 random splits for one response axis in one cohort. Numeric labels beside the box plots indicate medians. **b,** Median ICC by the number of respiratory events per recording in the corresponding sleep stage. Shaded bands show the interquartile range (IQR) across estimates within each stratum (96 for NREM and 72 for REM). **c,** ICC estimates for each response axis in each cohort. Reliability was quantified using ICC(A,1): two-way random effects, absolute agreement, single measure.

NREM: non-rapid eye movement; REM: rapid eye movement; PC: principal component; RMSSD: root mean square of successive differences between interbeat intervals; $SpO_2$: peripheral oxygen saturation.

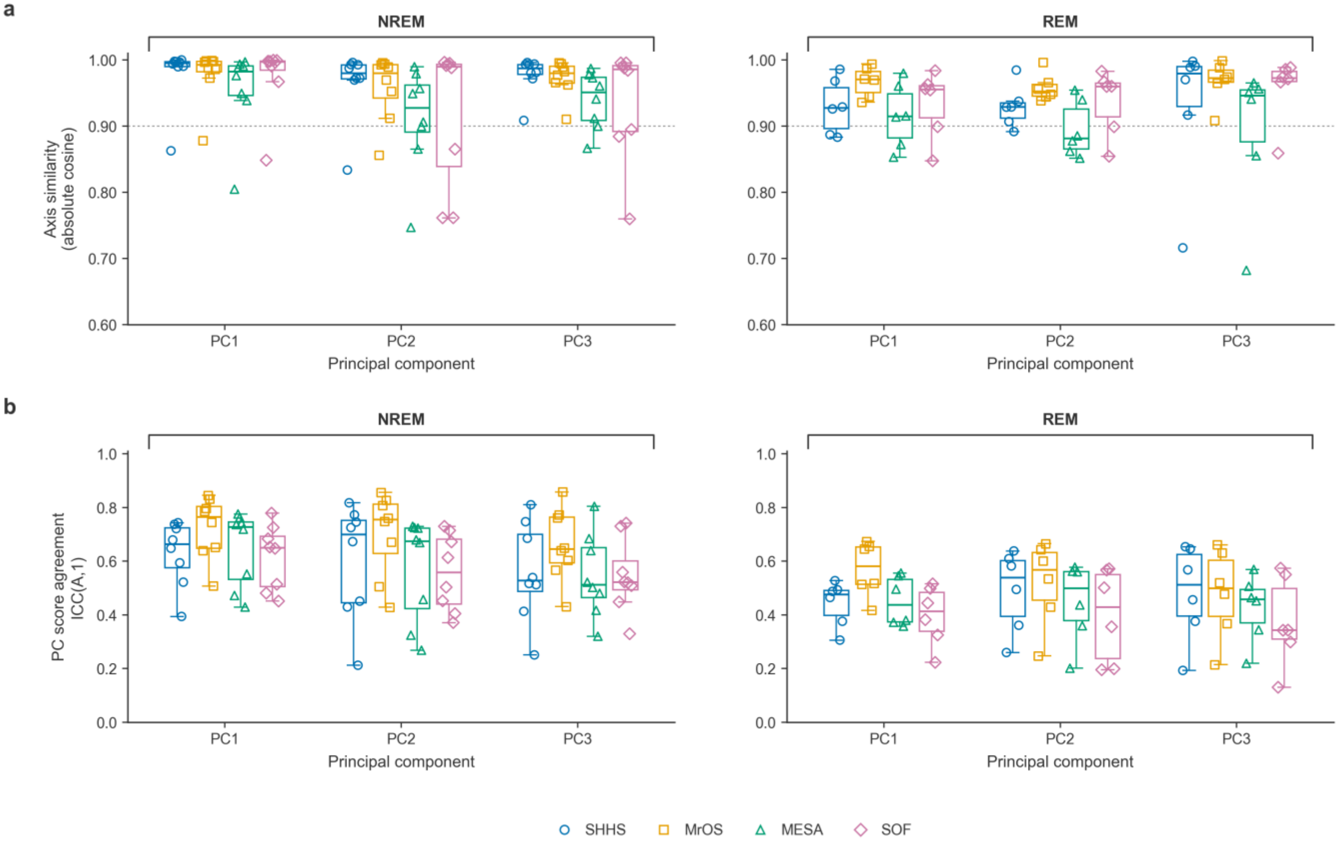


**Extended Data Fig. 7 | Agreement between response axes and scores derived from AI-based and manual annotations.** **a,** Absolute functional cosine similarity between response axes derived from AI-based and manual apnea, hypopnea and arousal annotations. Manual annotations were obtained from the National Sleep Research Resource (NSRR). Comparisons were performed within each cohort for NREM (left) and REM (right) response, with components matched one-to-one by shape. The dashed line indicates 0.90. **b,** Agreement between participant-level scores from the two annotation sources, quantified using ICC(A,1): two-way random effects, absolute agreement, single measure. Scores were computed using pooled response axes derived separately from AI-based and manual annotations across the four development cohorts. Each point represents one response in one cohort (eight NREM and six REM responses). Box plots show the median and interquartile range (IQR); whiskers extend to the most extreme values within 1.5 × IQR.

NREM: non-rapid eye movement; REM: rapid eye movement; ICC: intraclass correlation coefficient.

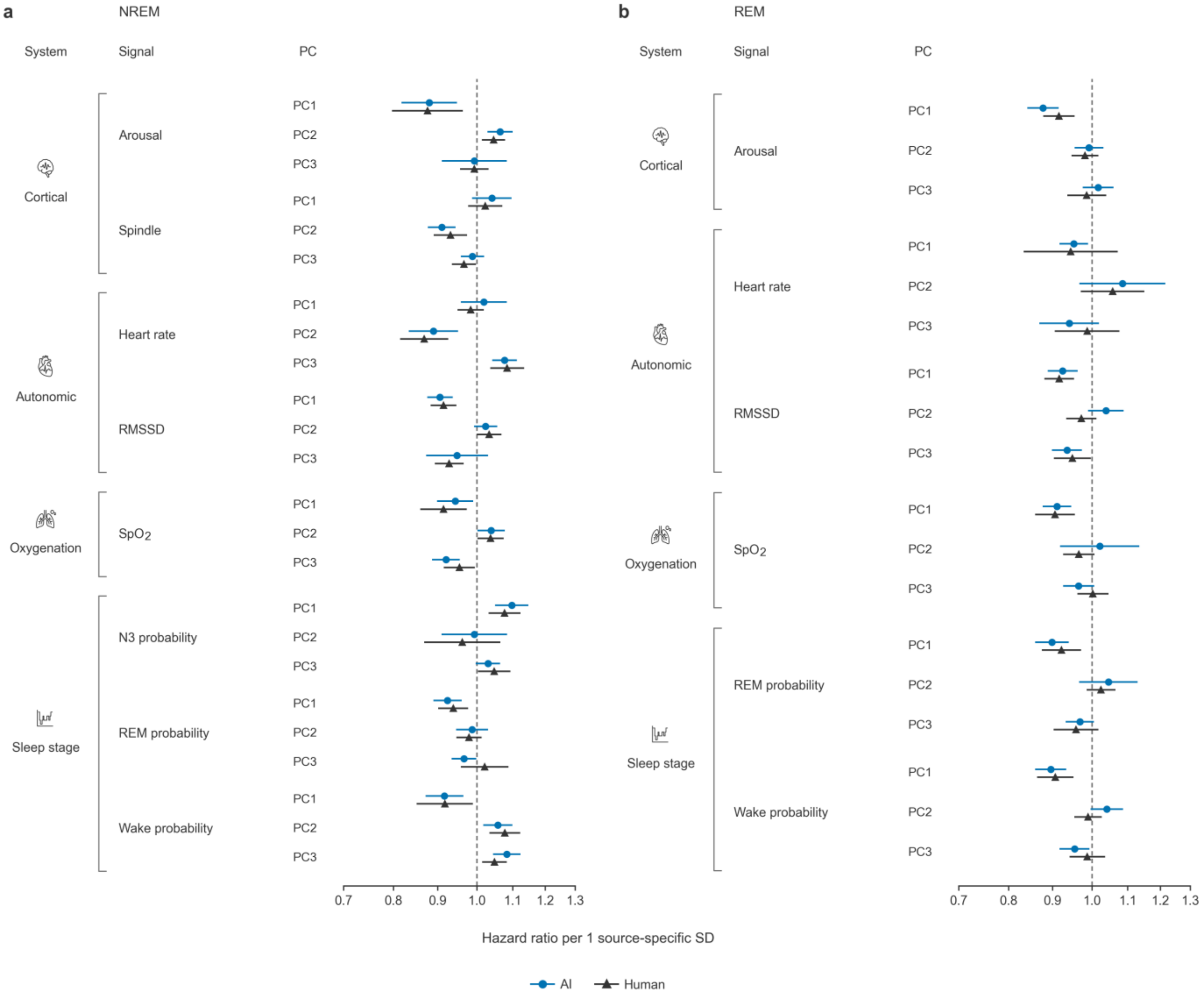


**Extended Data Fig. 8 | All-cause mortality associations of response axes derived from AI-based and manual annotations.** Pooled hazard ratios (HRs) for all-cause mortality per 1 SD increase in the **(a)** NREM and **(b)** REM responses, derived from AI-based annotations (blue circles) or manual annotations released by the National Sleep Research Resource (NSRR; black triangles) of respiratory events and arousals. Axes for manual annotations were derived independently with the same procedure and matched to the AI axes by component shape and sign; PC labels follow the AI order. Each score was standardized by its own s.d. Cohort-specific Cox models in SHHS, MrOS, MESA and SOF used identical participants and covariates for both sources (age, sex, race, BMI, AHI, total sleep time, T90, arousal index and the corresponding NREM or REM sleep percentage) and were pooled by random-effects meta-analysis. Horizontal lines show 95% confidence intervals; the dashed line marks HR = 1; the x axis is on a logarithmic scale. No axis differed significantly between sources (paired comparison, Benjamini–Hochberg $q \geq 0.05$ across 42 axes). AHI: apnea–hypopnea index; BMI: body mass index; NREM: non-rapid eye movement; REM: rapid eye movement; RMSSD: root mean square of successive differences; T90: percentage of total sleep time with $SpO_2$ below 90%.

**Extended Data Table 1. Demographic characteristics of the study cohorts**.

| Characteristic | SHHS | MESA | MrOS | SOF | MGH |
| --- | --- | --- | --- | --- | --- |
| Participants, $N$ | 5615 | 1989 | 2852 | 441 | 7319 |
| Male, $n$ (%) | 2675 (47.6%) | 915 (46.0%) | 2852 (100.0%) | 0 (0.0%) | 3546 (48.5%) |
| White race, $n$ (%) | 4755 (84.7%) | 721 (36.2%) | 2591 (90.8%) | 404 (91.6%) | 5654 (80.2%) |
| Age, years | 63.1 ± 11.2 | 68.5 ± 9.1 | 76.4 ± 5.5 | 82.8 ± 3.1 | 49.7 ± 15.5 |
| BMI, kg/$m^2$ | 28.1 ± 5.1 | 28.7 ± 5.5 | 27.2 ± 3.8 | 27.6 ± 4.7 | 30.3 ± 7.1 |
| AHI, events per hour | 13.2 (6.7–23.7) | 18.4 (9.5–33.2) | 17.0 (9.0–30.0) | 12.1 (6.4–22.2) | 1.5 (0.4–5.0) |
| Total sleep time (TST), minute | 364.3 ± 60.0 | 365.3 ± 77.6 | 358.3 ± 66.3 | 351.5 ± 72.4 | 365.7 ± 72.9 |
| T90, % of TST | 0.2 (0.0–1.9) | 0.6 (0.0–3.2) | 1.0 (0.0–4.0) | 0.7 (0.1–2.8) | 0.1 (0.0–0.9) |
| Arousal index, events per hour | 16.8 (12.0–23.6) | 19.8 (13.9–28.1) | 21.0 (15.0–29.0) | 18.2 (12.2–26.3) | 12.3 (4.9–24.0) |
| NREM sleep, % of TST | 80.1 ± 6.2 | 81.9 ± 6.6 | 80.8 ± 6.6 | 81.6 ± 7.3 | 85.1 ± 7.7 |
| REM sleep, % of TST | 19.9 ± 6.2 | 18.1 ± 6.6 | 19.3 ± 6.6 | 18.4 ± 7.3 | 14.9 ± 7.7 |
| All-cause deaths, n | 1238 | 302 | 2044 | 105 | 326 |
| Follow-up, years | 11.0 ± 3.1 | 9.3 ± 1.8 | 12.0 ± 5.7 | 6.4 ± 1.6 | 10.9 ± 3.6 |

Values are mean ± s.d., median (25th–75th percentile) for AHI, T90 and arousal index, or n (%).

T90 is the percentage of total sleep time with oxygen saturation below 90%; NREM and REM percentages are relative to total sleep time. SHHS: Sleep Heart Health Study; MESA: Multi-Ethnic Study of Atherosclerosis; MrOS: Osteoporotic Fractures in Men Study; SOF: Study of Osteoporotic Fractures; MGH: Massachusetts General Hospital; BMI: body mass index; AHI: apnea–hypopnea index; NREM: non-rapid eye movement; REM: rapid eye movement.

### Extended Data Table 2. Sleep annotation and physiological response signal extraction parameters.

| Domain | Response track | Source signal(s) | Representation | Analysis sampling frequency | AI tool | Extraction parameters |
| --- | --- | --- | --- | --- | --- | --- |
| Apnea and hypopnea | - | Airflow, RIP, $SpO_2$ | Binary | 1 Hz | CAISR[1] | Default CAISR respiratory scoring: 60-Hz notch and 10-Hz low-pass filtering; 10-Hz processing. Apneas required ≥90% airflow reduction for ≥10 s, with subtype determined by respiratory effort. Hypopneas required ≥30% airflow reduction for ≥10 s plus ≥3% desaturation or arousal. Desaturations were identified within a 50-s window. RIP provided a fallback when airflow signals were unavailable or too noisy. Apnea termination defined time zero. |
| Cortical | Arousal | EEG, EOG, ECG, chin EMG | Binary | 1 Hz | CAISR[1] | Default CAISR ArousalNet: two EEG channels plus EOG, ECG and chin EMG; 60-Hz notch and 0.3–35-Hz band-pass filtering; resampling to 128 Hz. The model produced arousal probabilities at 2 Hz, followed by AASM-based post-processing, including ≥1 s of chin EMG activation for REM arousals. Binary arousal annotations were analyzed at 1 Hz. |
| Cortical | Spindle | EEG | Binary | 1 Hz | LUNA[2] | EEG-derived spindle intervals. Each 1-s bin was coded as 1 if it overlapped a spindle and 0 otherwise. Responses were analyzed in NREM sleep only. |
| Autonomic | Heart rate | ECG | Continuous | 10 Hz | NeuroKit2[3] | ECG-derived heart rate sampled at 0.1-s intervals and aligned to apnea termination using the corresponding sample timestamps. |
| Autonomic | RMSSD | ECG | Continuous | 1 Hz | NeuroKit2[3] | RMSSD was expressed in milliseconds and calculated in 10-s windows advanced in 1-s steps. Each estimate was assigned to the center of its window. |
| Oxygenation | Oxygen saturation ($SpO_2$) | $SpO_2$ | Continuous | 1 Hz | _ | Pulse-oximetry measurements sampled at 1-s intervals and aligned to apnea termination. |
| Sleep stage | N3, REM and wake probabilities | EEG, EOG | Continuous | 2 Hz | U-Sleep[4,5] | U-Sleep estimates of N3, REM and wake probabilities from EEG and EOG, sampled at 0.5-s intervals. N3 probability responses were analyzed in NREM sleep only; REM and wake probability responses were analyzed separately in NREM and REM sleep. |

Analysis sampling frequencies refer to the responses used in this study. CAISR: Complete Artificial Intelligence Sleep Report; ECG: electrocardiography; EEG: electroencephalography; EOG: electro-oculography; NREM: non-rapid eye movement; REM: rapid eye movement; RMSSD: root mean square of successive differences. AASM: American Academy of Sleep Medicine; EMG: electromyography; RIP: respiratory inductance plethysmography.

**Extended Data Table 3. Definitions of sleep metrics and mortality variables across cohorts.**

| Covariates | Variable Name | Description |
| --- | --- | --- |
| **SHHS** | | |
| AHI | ahi_a0h3a | Apnea-Hypopnea Index: (Apneas with no oxygen desaturation threshold used and with or without arousal+ hypopneas with > 30% flow reduction and >= 3% oxygen desaturation or with arousal) / hour of sleep from type II polysomnography |
| Arousal Index | nsrr_phrnumar_f1 | Arousal Index: Number of arousals per hour of sleep from polysomnography |
| Death indicator | vital | Vital status (0=dead) |
| CVD death indicator | cvd_death | Cardiovascular Disease (CVD) death (as recorded in parent studies datasets) |
| Follow up days | censdate | Date of last contact/death |
| **SOF** | | |
| AHI | ahi_a0h3a | Apnea-Hypopnea Index: (Apneas with no oxygen desaturation threshold used and with or without arousal+ hypopneas with > 30% flow reduction and >= 3% oxygen desaturation or with arousal) / hour of sleep from type II polysomnography |
| Arousal Index | nsrr_phrnumar_f1 | Arousal Index: Number of arousals per hour of sleep from polysomnography |
| Death indicator | V8DEATH | all cause death post visit 8 |
| CVD death indicator | V8DTHCVD | atherosclerosis death post visit 8 |
| Follow up days | V8FOLALL | overall follow-up time (days) post visit 8 |

| Covariates | Variable Name | Description |
| --- | --- | --- |
| **MESA** | | |
| AHI | ahi_a0h3a | Apnea-Hypopnea Index: (Apneas with no oxygen desaturation threshold used and with or without arousal+ hypopneas with > 30% flow reduction and >= 3% oxygen desaturation or with arousal) / hour of sleep from type II polysomnography |
| Arousal Index | nsrr_phrnumar_f1 | Arousal Index: Number of arousals per hour of sleep from polysomnography |
| Death indicator | dth | Death: 0=No; 1=Yes |
| CVD death indicator | dthtype = 1 OR<br>dthtype = 2 OR<br>dthtype = 3 OR<br>dthtype = 4 | 1=Atherosclerotic coronary heart disease<br>2=Stroke<br>3=Atherosclerotic disease other than coronary disease, stroke<br>4=Other cardiovascular disease, not defined above<br>5=non-cardiovascular disease<br>6=Death type unknown- no death certificate<br>9=non-cardiovascular disease (Ineligible for Review)<br>999=Pending adjudication |
| Follow up days | dthtt - e15dyc | e15dyc: Time between first and fifth visits, in days<br>dthtt: Time to all-cause death; or if censored, time to last F/U completed or 12/31/2020 if a follow up is known to have been completed on or after 1/1/2020 (days) |
| **MrOS** | | |
| AHI | poahi3a | Apnea-Hypopnea Index: (Apneas with no oxygen desaturation threshold used and with or without arousal+ hypopneas with > 30% flow reduction and >= 3% oxygen desaturation or with arousal) / hour of sleep from type II polysomnography |
| Arousal Index | POAI_ALL | Arousal Index: Number of arousals per hour of sleep from polysomnography |
| Death indicator | DADEAD (DEATH Y/N: ALL CAUSE MORTALITY) | Death<br>0=No<br>1=Yes |
| CVD death indicator | DACARDIO (DEATH FROM CARDIOVASCU.: OTHER DEATHS .M) | 1=Atherosclerotic coronary heart disease<br>2=Stroke<br>3=Atherosclerotic disease other than coronary disease, stroke<br>4=Other cardiovascular disease, not defined above<br>5=Non-cardiovascular disease<br>6=Death type unknown- no death certificate<br>9=Non-cardiovascular disease (Ineligible for Review)<br>999=Pending adjudication |
| Follow up days | FUVSDT | Follow-up time from Sleep Visit, days |

AHI: apnea–hypopnea index; CVD: cardiovascular disease; SHHS: Sleep Heart Health Study; SOF: Study of Osteoporotic Fractures; MESA: Multi-Ethnic Study of Atherosclerosis; MrOS: Osteoporotic Fractures in Men Study.
